# What intermittent records can decide: a preregistered evaluation of assumptions, error control and measurement coverage for an intraoperative hypotension quality measure

**DOI:** 10.64898/2026.12.17.26370726

**Authors:** Haoyu Du, Chenyu Sun

## Abstract

**Objective:** Quality measures such as MPOG BP-03 (mean arterial pressure <65 mmHg for >15 minutes) fill gaps in intermittent records by convention. We asked which cases such records can decide under explicit assumptions, and with what error, hypothesizing that a rate tolerance calibrated to 1% error would halve 5-minute carry-forward’s indeterminacy.

**Materials and Methods:** In a preregistered secondary analysis of VitalDB (Korea, 2016–2017) and MOVER (USA, 2015–2022), arterial references were masked at real cuff-reading times. Cases were classified as flagged, not flagged or indeterminate under the specification’s carry-forward (level 1) and the rate tolerance, calibrated by conformal risk control (level 2). We also analyzed simulated cuff error, paired cuff records and cuff-only patients.

**Results:** In 1,055 VitalDB test cases, level 1 left 16.6% indeterminate (error 1.2%) and level 2 18.2% (error 1.5%); the hypothesis was not supported (relative reduction −9.7%; 95% CI −27.5% to 4.7%). In MOVER, level 2 left more indeterminate (22.8% vs 13.0%). The binary rule erred in 4.5%, missing cases with >30 low minutes (level-2 misses: 16–20). With simulated cuff error, even assumption-free decisions erred in 4.0%. With a 26-mmHg reading tolerance, 98.4% of 863 paired cases (binary-rule error 37.1%) and 97.3% of 2,331 cuff-only patients were indeterminate; hourly cuff readings fell from 26.3 to 1.1 after cannulation (post hoc).

**Discussion:** A calibrated rate assumption decided no more cases than the specification’s carry-forward; decidability was set by measurement coverage and accuracy.

**Conclusion:** Measure specifications should report indeterminate cases separately and state how unrecorded time is handled.

## BACKGROUND AND SIGNIFICANCE

Quality measures computed from electronic health records increasingly drive clinician feedback and quality reporting in anesthesia care,[1] although such records reflect care processes as well as physiology.[2] BP-03 of the Multicenter Perioperative Outcomes Group (MPOG) flags a case when mean arterial pressure (MAP) is below 65 mmHg for more than 15 minutes.[3] The measure describes a continuous trajectory but is computed from a record. Without an arterial line, that record consists of cuff readings taken every few minutes, and gaps are common: intervals of 10 minutes or more occurred in 5.5% of anesthetics without arterial monitoring in one series,[4] and gaps of at least 6 minutes in 21% to 28% of cesarean deliveries.[5]

Specifications fill unrecorded time by convention. BP-03 credits each reading for up to 5 minutes, which implies that uncovered time is not low; TEMP-03 counts a case without a qualifying temperature as adverse.[3] In earlier work on the same databases, a substantial share of cases could not be classified without such a convention, and plausible implementation choices reclassified cases in both directions.[6]

Missing-data methods model the unrecorded trajectory and return a single answer whose correctness depends on the model.[7, 8] Partial identification reports bounds,[9] and a rule with a reject option[10] can abstain where they straddle a threshold, but without assumptions the bounds are often too wide to be useful. Conformal risk control can calibrate an assumption so that the expected proportion of wrong decisions stays below a chosen level, without requiring the assumption to be true.[11]

If a calibrated assumption about how fast blood pressure changes lets many more records be decided with controlled error, quality programs could report decisions where the record alone cannot. If not, the limits of a measure are set by measurement, and specifications should say so.

## OBJECTIVE

In a preregistered analysis of two perioperative databases, we evaluated which BP-03 classifications intermittent records can decide under explicit assumptions, and with what error. The primary hypothesis was that a calibrated rate tolerance would substantially reduce indeterminacy relative to the specification’s carry-forward rule. Secondary questions concerned real cuff records, cuff-only patients and how 15 specifications handle incomplete records.

## MATERIALS AND METHODS

### Study design, registration and reporting

This secondary analysis of two de-identified databases is reported following RECORD,[12] with the STARD 2015 items on indeterminate results.[13] The plan, including hypotheses, decision criteria, parameter grids and 18 sensitivity analyses, was registered on 29 November 2026 (osf.io/tj6mu) before the study’s real-data analyses; analysis code, tested on synthetic data only, was frozen beforehand (tag `l3a-freeze-r1`, commit 1226b6a). The registration documented prior knowledge of these data, including a masking stress test from our earlier study,[6] and prespecified this article’s structure should the primary hypothesis fail (Item 23).

### Data sources

VitalDB contains intraoperative recordings from 6,388 cases at Seoul National University Hospital, 2016–2017.[14] We included adults under general anesthesia (5,989) and excluded organ procurement (12) and one case with invalid anesthesia times, leaving 5,976 (Table 1). MOVER contains electronic health record (EHR) data from one US academic center, 2015–2022, with vital signs stored at documentation intervals.[15] It supplied reading times of 38,024 cuff-only donor cases, an external repetition of the primary analysis in arterial-line cases, and descriptive analyses; donor and repetition cases were outside our earlier study’s cohorts.

**Table 1.** Study population and analysis sets.

| Step | Cases | Note |
|---|---|---|
| **VitalDB** |  |  |
| Adults under general anesthesia | 5,989 | of 6,388 |
| Excluded: ASA 6 (organ procurement) | 12 | registered exclusion |
| Excluded: anesthesia end not after start | 1 | registered exclusion |
| Study population | 5,976 |  |
| Arterial track | 3,641 |  |
| — no measure window with ≥10 valid reference minutes | 188 |  |
| — with measure window | 3,453 |  |
| — reference indeterminate | 813 (23.5%) | excluded from calibration and testing |
| — reference determinate | 2,640 | training 542 / calibration 1,043 / test 1,055 |
| — paired test cases (arterial and cuff tracks) | 863 | H-B |
| Cuff track only | 2,331 | transport (H-D) |
| Neither track | 4 |  |
| **MOVER** |  |  |
| Case pool of the earlier study[6] | 49,956 | H1, H2 and RQ2 (descriptive): 9,095 with and 40,861 without an arterial line |
| Donor cases (reading times only) | 38,024 | S2; without an arterial line and outside the earlier study’s cohorts |
| Arterial-line cases for repetition | 7,975 | outside the earlier study’s cohorts; 22 excluded for missing anesthesia times |
| — no measure window with ≥10 valid reference minutes | 16 |  |
| — with measure window | 7,959 |  |
| — reference indeterminate | 3,805 (47.8%) | excluded from calibration and testing |
| — reference determinate | 4,154 | training and calibration 2,466 / test 1,688 |

Note: Of the 188 VitalDB arterial-track cases without a measure window, 187 had no valid reference minute in the window (counted as “other” in the analysis of actual records) and 1 had 1–9. MOVER reference-indeterminate cases are the difference between cases with a measure window and those with a determinate reference (Supplementary S2.2).

### Measure and reference

BP-03 followed the 2020 MPOG specification (updated 5 October 2021): MAP below 65 mmHg for more than 15 minutes, from the first valid reading after anesthesia start to anesthesia end (the specification also uses room times); each reading covers up to 5 minutes, and uncovered time counts as not low (implied, not stated; Supplementary Table S7.2).[3]

The reference standard was the arterial track, summarized per minute as the median of valid samples (2020 artifact rules and a 20–200 mmHg range; Supplement); a minute with fewer than half of its samples valid was missing. The reference label was three-valued: flagged if more than 15 minutes were certainly low, not flagged if low plus missing minutes were at most 15, and indeterminate otherwise. Only cases with a determinate reference entered calibration and testing; excluded cases entered two prespecified sensitivity analyses.

### Recording conditions

In the primary condition (S2), each reference case received the reading times of a MOVER cuff-only case drawn from the 200 closest in window length, aligned at the window start; readings took their minute’s reference value without error (cuff error: sensitivity analysis). Fixed intervals (S1) and margin-based schedules (S3) were secondary. In the paired condition (P), the patient’s own cuff readings (detected from value changes; Supplement) were the record.

### Methods compared

Each method returns flagged, not flagged or indeterminate; levels 1 and 2 decide a case only when every trajectory within their envelopes gives the same classification.

- **Specification binary.** The published rule; never indeterminate.
- **Level 1.** The same 5-minute carry-forward, three-valued: uncovered minutes may take any value. Carry-forward is itself an assumption (no change for 5 minutes); level 1 without carry-forward assumes nothing.
- **Level 2 (calibrated rate tolerance).** Within a gap between readings a at t_a_ and b at t_b_, MAP at minute t lies between L_t_ = max(20, a − r(t − t_a_), b − r(t_b_ − t)) and U_t_ = min(200, a + r(t − t_a_), b + r(t_b_ − t)) (Figure 1). Where |b − a| exceeds r(t_b_ − t_a_), the gap’s rate is raised to |b − a|/(t_b_ − t_a_) and the envelope reduces to the line between the readings (relaxation); the calibrated r is a tolerance, not a physiological limit.
- **Level 2, learned.** Each gap’s rate is λ times a gradient-boosting 0.9-quantile prediction from record features and, in a variant, companion signals such as heart rate and end-tidal CO_2_ (Supplement).
- **Level 3.** An Ornstein–Uhlenbeck bridge; a case is decided when the probability of a label is at least p.
- **Statistical benchmark.** Gradient boosting with abstention, using record features and level-2 bounds at fixed rates; post hoc, an L1-penalized logistic regression and an Explainable Boosting Machine[16, 17] with the same features.

**Figure 1.**
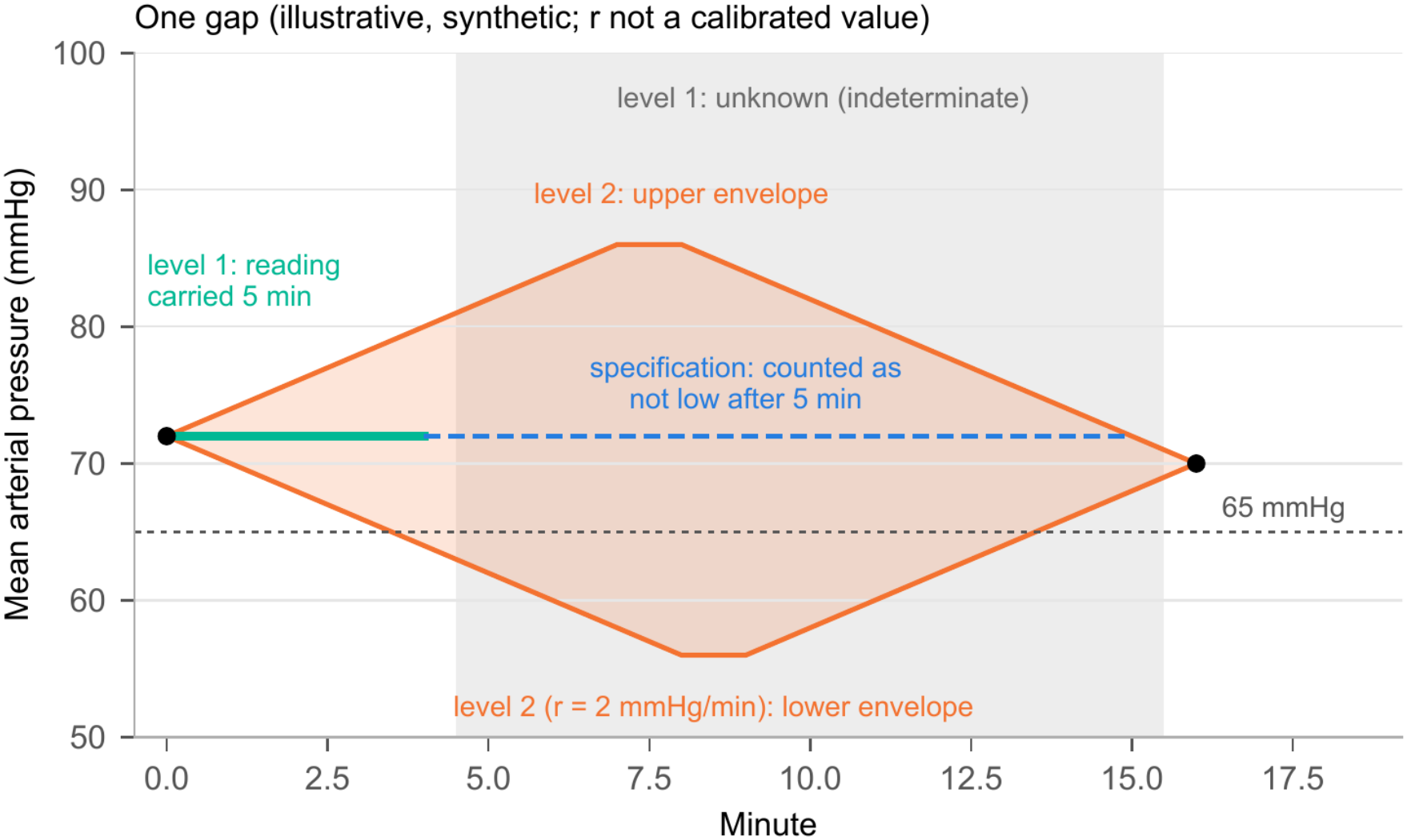
Concept (illustrative synthetic gap, r = 2 mmHg/min, not a calibrated value): the specification binary, level 1 and level 2 on one gap, showing that levels 1 and 2 are not nested.

Levels 1 and 2 are not nested: level 1 assumes no change for up to 5 minutes, level 2 allows change at rate r in every gap.

### Error and calibration

The **error proportion** was the number of cases decided wrongly divided by all cases; indeterminate cases are not errors, as in selective prediction.[18] Because abstention lowers this proportion, and diagnostic accuracy studies often count indeterminate results as errors,[19, 20] we also report the proportion wrong or indeterminate, and the error among decided cases, which was not controlled.

A training fold of 20% of patients was fixed; the remaining patients were split equally into calibration and test sets, once for the main analysis and 200 times for repeated evaluation. Parameters (r, λ, p, the benchmark’s abstention threshold and, post hoc, level 1’s carry-forward limit k from 30 down to 0 minutes) were chosen by conformal risk control:[11] with loss L_i_(θ) = 1 if case i is decided wrongly and R̂_n_(θ) its mean over n calibration cases, θ is the first value along a path from aggressive to conservative with (n·R̂_n_(θ) + 1)/(n + 1) ≤ α, α = 1%. With exact readings, the path ends at zero loss (for r, no rate assumption). The guarantee bounds the expected error proportion if calibration and test cases are exchangeable; it does not require the assumption to be true. Learn-then-Test gave a high-probability version.[21]

Proportions have Wilson intervals. Differences have patient-level bootstrap intervals on the main test set with parameters held fixed; these are conditional on the calibration set, and the 200 repeated splits show variability from calibration.

### Hypotheses

The primary hypothesis (H-A; VitalDB, S2, α = 1%) required all of: (i) a relative reduction in the indeterminate proportion, level 2 versus level 1, of at least 50% with a lower 95% confidence limit above 0; (ii) a one-sided 95% Wilson upper bound of level-2 test error of at most 2%; (iii) a mean level-2 test error over 200 repeated splits of at most 1%. H-A was repeated in MOVER arterial-line cases.

For paired records (H-B), the registered descriptive quantities were the errors of the binary rule and level 1 and the indeterminate proportion of level 2 with a reading tolerance δ (training-fold 95th percentile of same-minute |cuff − arterial|), predicted at 20%–40%. The registration noted that cuffs may be cycled less often alongside an arterial line. Secondary hypotheses concerned learned rates (H-C), companion signals (H-C′) and transport to cuff-only patients by covariate-shift weighting (H-D0, H-D), with sensitivity to unmeasured selection (marginal sensitivity model, Γ = 1–3).[22, 23] They were not adjusted for multiplicity.

#### Specification audit (deviation)

Fifteen measures of the 2020 specification were classified into seven registered categories of handling incomplete records (for example, missing data presumed normal or adverse, exclusion, explicit defaults; Supplementary S7). Two AI-assisted readings preceded registration: one by an AI model and one blinded verbatim extraction by a second AI tool, whose quotations were checked by program against the cited pages. The registered blind human reading was not done. Because the categories were refined after the two readings were compared, before registration, the readings are not independent of them; we report their differences and the reconciled classification, not an agreement statistic.

### Missing data and exclusions

Missing readings are the object of study and are handled by the methods. Cases were excluded for an indeterminate reference (813) or fewer than 10 valid reference minutes (188). In MOVER, 22 repetition cases without anesthesia times were excluded under the registered rule after the analysis had stopped on them (a deviation). Missing weighting covariates were handled as registered.

### Post hoc analyses

Six post hoc steps followed the registered results; each plan, including how results would be read, was committed and tagged before its code was written or run (plan versions 1–2.4; Supplement). Step 6, planned after an internal review, calibrated level 1, counted rate relaxation, compared excluded with included cases, restricted the institution-level intervals to test cases and computed the registered repeated-split percentiles, which the registered run had not reported. All steps used the registered splits, records and α and changed no registered code or result (evidence status: Supplementary Table S6.4).

### Software, reproducibility and data protection

Analyses used Python 3.13 and R 4.6 (Supplementary S2.3). Every result came from two repeated runs required to be byte-identical. MOVER data were processed only on the first author’s computer; only aggregates left it, and counts of 1–10, and proportions revealing them, are shown as <11 or upper limits.

#### Ethics

The Biomedical Ethics Committee of Anhui Medical University reviewed and approved this secondary analysis (No. 81260698). MOVER creation was approved with consent waived by the University of California, Irvine institutional review boards,[15] and MOVER was used under its data use agreement. VitalDB collection was approved with written consent waived by the Seoul National University Hospital institutional review board (H-1408-101-605).[14]

## RESULTS

### Study population

Of 5,976 VitalDB cases, 3,641 had an arterial track and 3,453 a window with at least 10 valid reference minutes (Table 1). The reference was indeterminate in 813 (23.5%), leaving 2,640 cases (542 training, 1,043 calibration, 1,055 test; fewer than the 1,100–1,400 test cases expected, because more references were indeterminate). In MOVER, 1,688 arterial-line test cases entered the repetition.

### Primary hypothesis

Under S2, the binary rule erred in 4.5% (48/1,055). Level 1 left 16.6% indeterminate with 1.2% error (90.7% indeterminate without carry-forward). Level 2 (r = 2.6 mmHg/min) left 18.2% indeterminate with 1.5% error (Tables 2 and 3). The relative reduction was −9.7% (95% CI −27.5% to 4.7%), so criterion (i) failed; the upper error bound was 2.27%, so (ii) failed; the mean error over repeated splits was 0.86% (2.5th–97.5th percentiles 0.29%–1.90%, computed post hoc), meeting (iii). **The primary hypothesis was not supported.**

**Table 2.** Decisions against the reference, VitalDB S2 test set (n = 1,055; reference flagged 433, not flagged 622)

| Method | Ref. flagged: flagged / indet. / not flagged | Ref. not flagged: flagged / indet. / not flagged | Error, % (all cases) | Indet., % | Selective error, % | Ref. flagged with >15–20 low minutes (n = 98): flagged / indet. / not flagged |
|---|---|---|---|---|---|---|
| Specification binary | 392 / 0 / 41 | 7 / 0 / 615 | 4.55 | 0 | 4.55 | 67 / 0 / 31 |
| Level 1 (carry-forward) | 392 / 35 / 6 | 7 / 140 / 475 | 1.23 | 16.59 | 1.48 | 67 / 26 / 5 |
| Level 2, global (r = 2.6) | 302 / 117 / 14 | 2 / 75 / 545 | 1.52 | 18.20 | 1.85 | 21 / 63 / 14 |
| Level 2, learned (λ = 0.3) | 310 / 114 / 9 | 0 / 86 / 536 | 0.85 | 18.96 | 1.05 | 19 / 70 / 9 |
| Level 2, learned + companion | 309 / 115 / 9 | 0 / 77 / 545 | 0.85 | 18.20 | 1.04 | 20 / 69 / 9 |
| Level 3, OU bridge (p = 0.93) | 375 / 55 / 3 | 14 / 103 / 505 | 1.61 | 14.98 | 1.90 | 49 / 46 / 3 |

Note: Counts for reference-flagged cases are from the post hoc severity analysis; counts for reference-not-flagged cases are derived as the total number of indeterminate cases minus those among reference-flagged cases, and the number of false flags from the registered primary table. Statistical classifiers are in Supplementary Table S6.2e; stratified counts are in Table S6.2f. Selective error = errors among decided cases.

**Table 3.** Level 1, calibrated level 1 and level 2 in both databases: main split and 200 repeated splits.

| Database (test cases) | Method | Main split: parameter | Main split: indeterminate, % | Main split: error, % | Repeated splits†: indeterminate, % | Repeated splits†: error, % |
|---|---|---|---|---|---|---|
| VitalDB (1,055) | Level 1, specification | k = 5 | 16.59 | 1.23 | — | — |
|  | Level 2, global | r = 2.6 | 18.20 | 1.52 | 20.40 (15.75–24.92) | 0.86 (0.29–1.90) |
|  | Relative reduction, level 2 vs level 1 (registered primary comparison), % |  | −9.71 (95% CI −27.52 to 4.71) |  |  |  |
|  | Calibrated level 1 (post hoc) | k = 5 | 16.59 | 1.23 | 30.79 (12.88–38.16); k = 4 in 148, 5 in 46, other 6 | 0.71 (0.28–1.56) |
|  | Level 2 − calibrated level 1, points (post hoc) |  | 1.61 (95% CI −0.85 to 4.24) |  | −10.39 (percentiles −20.60 to 9.78) |  |
| MOVER (1,688) | Level 1, specification | k = 5 | 13.03 | NR | — | — |
|  | Level 2, global | r = 2.7 | 22.81 | <0.65 | 22.44 (20.05–24.31) | 0.92 (<0.65–1.65) |
|  | Relative reduction, level 2 vs level 1 (registered repetition), % |  | −75.00 (95% CI −99.48 to −54.94) |  |  |  |
|  | Calibrated level 1 (post hoc) | k = 9 | 6.64 | <0.65 | 6.29 (4.93–7.45); k = 9 in 90, 10 in 52, 11 in 30, other 28 | 0.89 (<0.65–1.76) |
|  | Level 2 − calibrated level 1, points (post hoc) |  | 16.17 (95% CI 14.28 to 18.10) |  | 16.15 (percentiles 13.56 to 18.53) |  |

Note: k, carry-forward limit (minutes); r, rate tolerance (mmHg/min), both chosen by conformal risk control at α = 1% on the calibration set; the specification fixes k = 5. Error is over all test cases. Relative reduction = (level 1 − level 2)/level 1 in the indeterminate proportion; the registered criterion was at least 50%. Confidence intervals are patient-level bootstrap intervals with parameters held fixed. †Mean over 200 repeated splits, with 2.5th–97.5th percentiles in parentheses; the percentiles, and all calibrated level-1 results, were computed post hoc. Percentages are shown to two decimals, as in the source outputs. —, not computed (the registered run reported repeated splits for level 2 only). NR, not reported (the registered MOVER repetition reported indeterminate proportions only). MOVER proportions that could reveal a count of 1–10 are shown as upper limits (<0.65% = <11/1,688). Source: Supplementary Tables S3.4, S6.3a and S6.3b.

In MOVER, the calibrated rate was similar (r = 2.7), but level 2 left more cases indeterminate than level 1 (22.8% vs 13.0%; relative reduction −75.0%, 95% CI −99.5% to −54.9%; Table 3); criteria (ii) and (iii) were met. Of 245 MOVER test cases decided by level 1 but not by level 2, most turned on gaps of 3–4 minutes that carry-forward bridges.

At level 1’s error of 1.2%, the level-2 trade-off curve left 19.6% indeterminate (Figure 2), against 16.6% for level 1. Across ten independent donor draws (level 2, 15.5%–20.9%; level 1, 15.1%–19.1%), the range was as wide as the difference between methods. Applying BP-03’s exclusions (baseline MAP <60 mmHg; liver or lung transplantation) changed little (level 2: 18.9% indeterminate, 1.6% error).

**Figure 2.**
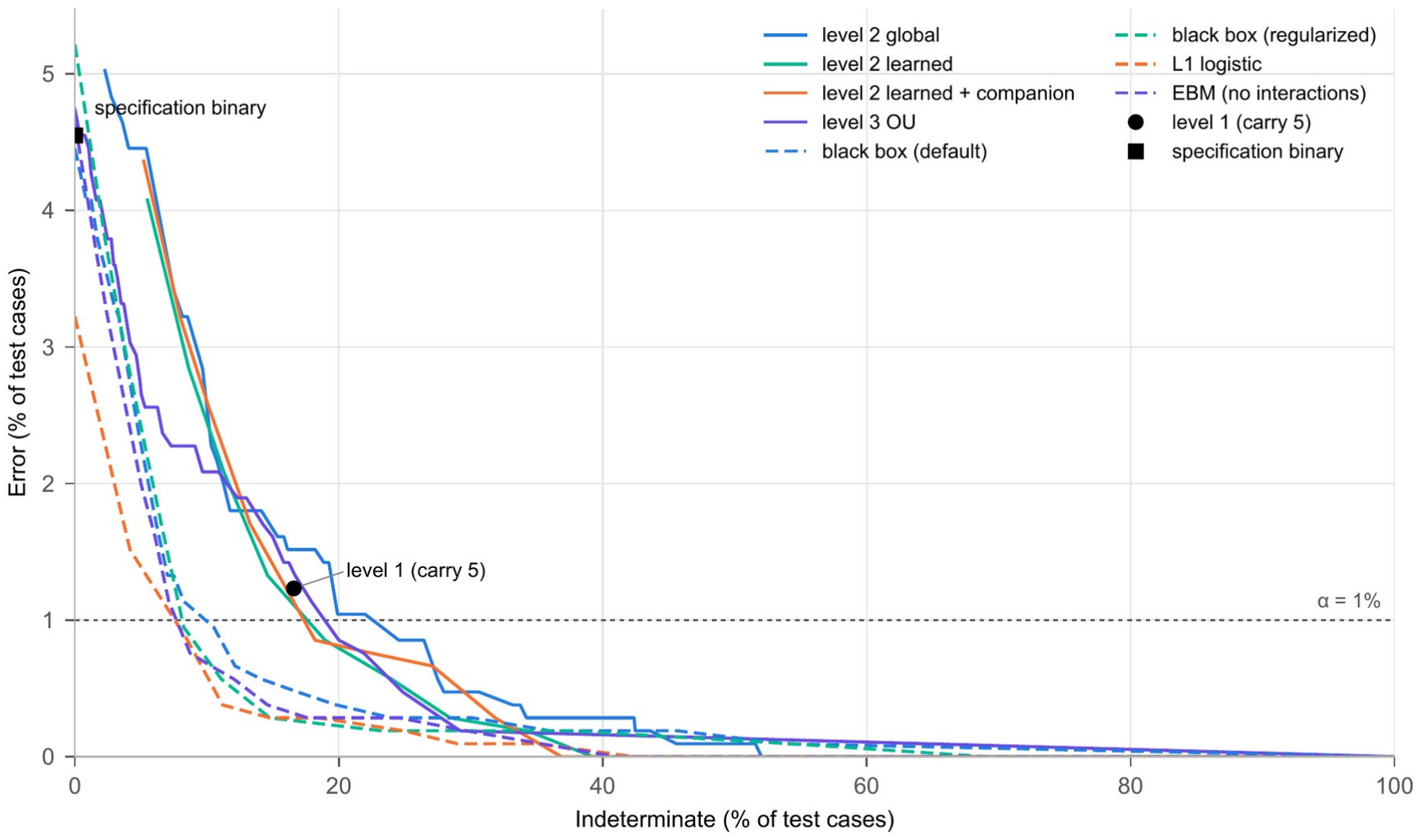
Error against indeterminate proportion on the VitalDB test set for every method: level-2 global, learned and companion paths, the OU bridge, the statistical classifiers (registered black-box benchmark, default and regularized; post hoc L1-penalized logistic regression and Explainable Boosting Machine), with level 1 and the specification binary as single points and a horizontal line at α = 1%. Curves trace each method’s test-set results across its parameter; the points selected on the calibration set are in Table 2 and Supplementary Table S6.2e.

Calibrating level 1’s carry-forward limit by the same rule (post hoc; Table 3) chose the specification’s 5 minutes on the VitalDB main split (no difference claimed); its test error, like level 2’s, exceeded α, which the expected-error guarantee permits in a single split. Over 200 repeated splits it mostly chose 4 minutes, leaving a minute uncovered between readings 5 minutes apart, and on average left more cases indeterminate than level 2 (30.8% vs 20.4%; percentiles of the difference spanned zero). In MOVER it chose 9 minutes and left far fewer cases indeterminate (6.6% vs 22.8%).

### Where the methods erred

Table 2 gives the three-by-two counts. The binary rule missed 41 reference-flagged cases, 10 with more than 20 and 4 with more than 30 low minutes. All 14 level-2 misses had 16–20 reference low minutes (median 17). Level 2 abstained more than level 1 on reference-flagged cases (27.0% vs 8.1%) and less on not-flagged cases (12.1% vs 22.5%). Counting indeterminate results as errors, 4.5% (binary rule), 17.8% (level 1) and 19.7% (level 2) were wrong or indeterminate.

Level 2 relaxed its rate in 24%–25% of gaps with readings on both sides, in 99% of test cases; treating those gaps as unknown would have left 68.8% (VitalDB) and 46.6% (MOVER) indeterminate and made 14 of the 16 VitalDB level-2 errors indeterminate (post hoc).

### Other assumptions

Learned rates did not decide more cases than the global rate (difference 0.8 percentage points; 95% CI −0.8 to 2.4; H-C not supported), nor did companion signals (−0.8; −1.9 to 0.4; H-C′ not supported). The Ornstein–Uhlenbeck bridge left 15.0% indeterminate with 1.6% error, mostly false flags (14 of 17). At 1.0% error on test-set trade-off curves, the learned rate left 17.6% indeterminate, the bridge 18.9%, the statistical benchmark 9.9%, and post hoc L1-logistic and additive boosting models 7.6% and 7.7%.

### Real cuff records

In 863 paired test cases (δ = 26.0 mmHg), the binary rule erred in 37.1% (6 false and 314 missed flags) and level 1 in 0.7%. Level 2 with tolerance left 98.4% indeterminate (of 14 decided cases, 1 wrong, 7%; 98.2% over repeated splits; Figure 3B), outside the predicted 20%–40% and 80.2 percentage points above the primary analysis; level 1 left 95.5% (post hoc).

**Figure 3.**
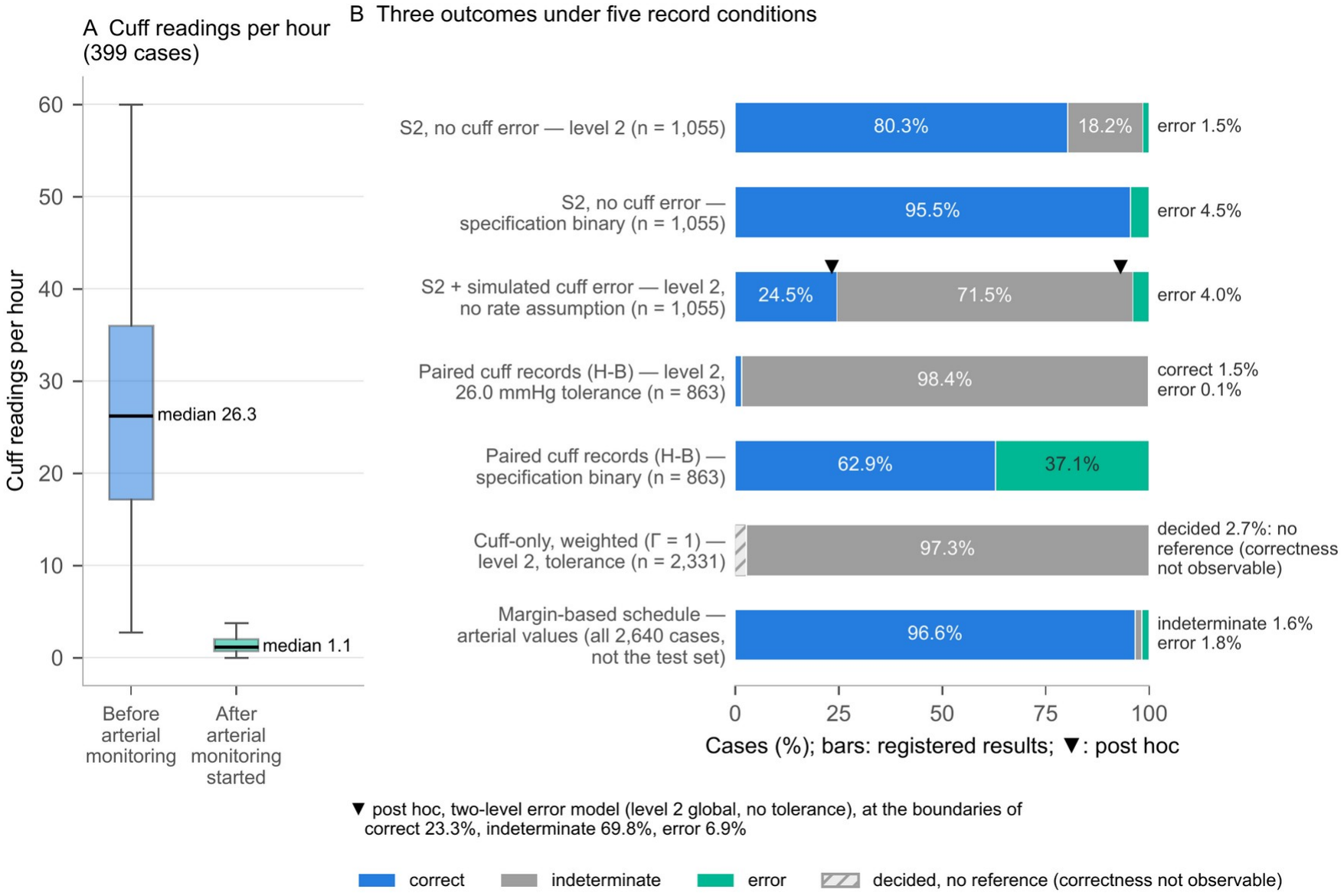
(A) Cuff readings per hour before and after the start of arterial monitoring (the first valid arterial reference minute; 399 VitalDB paired cases; post hoc). (B) Proportions decided correctly, indeterminate and wrong under five recording conditions; each bar names its method and number of cases: S2 records without error (level 2, VitalDB test set, n = 1,055; specification binary alongside); S2 with simulated cuff error (level 2 without a rate assumption, registered sensitivity analysis; post hoc two-level error model marked); real paired cuff records of arterial-line patients (H-B; level 2 with the 26.0 mmHg tolerance, n = 863, of which 14 were decided, 1 of them wrongly; specification binary alongside); cuff-only patients after weighted calibration (level 2 with tolerance, n = 2,331, Γ = 1; decided cases are hatched because, without a reference, their correctness cannot be observed); and a margin-based schedule (r_p_ = 2.5 mmHg/min; Supplementary S1.5 and Table S5.6) on arterial values without cuff error (all 2,640 cases, not the test set; with simulated cuff error added, a margin schedule left 53.9% indeterminate and 6.7% wrong in the test set, registered sensitivity analysis 5, Supplementary Table S4.2). Registered and post hoc results are marked.

The cause was coverage (post hoc). Within the recording, 90.7% of window minutes had no cuff reading within 5 minutes, against 5.2% among cuff-only cases; the median longest interval was 60 minutes among the 673 cases with at least two readings, and 132 cases had no reading in the window. Cuff readings fell from a median of 26.3 to 1.1 per hour once arterial monitoring started (399 cases; Figure 3A), and 95.2% of the binary rule’s misses recurred when arterial values were placed at the cuff times.

Agreement also limited decisions. With simulated errors matching these cuff–arterial differences (bias −1.9 mmHg, SD 13.7 mmHg) added to S2 records, level 2 without tolerance could not reach 1%: even with no rate assumption, its error was 4.0% (registered sensitivity analysis). With simulated between-patient offsets estimated from the same pairs (SD 7.5 mmHg; intraclass correlation 0.30), statistical models left 80%–88% indeterminate and level 2 with tolerance 94%–97% (post hoc); the latter was already 97.3% without error.

For 2,331 cuff-only cases, weighted calibration of level 2 with tolerance left 97.3% indeterminate at Γ = 1 and 99.4% at Γ = 3. The pre-transport check did not indicate different rates of change (ratio 0.60; 95% CI 0.26–1.17; 2- and 3-minute strata only). Under simulated selection, unweighted calibration did not exceed α as predicted (0.29%, 0.02%), so H-D was not supported (weighted, 0.13%, 0.02%). Per case, the choice made at Γ = 1 stopped meeting the Γ-robust bound at a median Γ of 1.50 (IQR 1.00–2.20).

### Uncertainty in the reference

The 813 cases with an indeterminate reference (median 14 missing reference minutes) resembled the 2,640 included cases in age, sex, body mass index, American Society of Anesthesiologists (ASA) class and emergency status (absolute standardized mean differences < 0.1), but had shorter operations (median 140 vs 160 minutes) and fewer transplant and hepatic procedures (post hoc; Supplementary Table S6.3d). Including them with worst-case loss gave a level-2 error of 15.0%; recalibrating with this loss kept error at 0.8% but left 73.0% indeterminate (prespecified). If none of the 191 such test cases decided by level 2 were wrong, error over all 1,380 test cases would be 1.2%; with the interpolated reference it was 1.4% (post hoc). In 200 cases with a waveform reference (sample means, without beat detection), the two references disagreed on 24 labels; level-2 error was 6.5% against the waveform and 1.0% against the numeric reference, and 11 of the 13 waveform errors were cases on which the references disagreed.

### Specification audit

The two readings agreed on pages, thresholds and windows for all 15 measures, and on the handling of incomplete records for 6; they differed for 7 and partly for 2, mostly in labels rather than text (Supplementary Tables S7.1 and S7.2). Reconciled, the 15 measures used all seven categories. BP-01 and BP-03 treat uncovered time as not low only by implication; TEMP-03 counts a case without a temperature of at least 36 °C, even with none recorded, as adverse.

### Secondary and exploratory results

On actual VitalDB records, BP-03 depended on the handling of incomplete records in 14.4% of arterial-line and 13.4% of other cases. In MOVER cuff records, the aliasing prediction (H1) met its point-estimate criterion, but only the 5-minute stratum stood out (2.6% of cases at exactly 15 counted minutes vs 1.2%–1.5% in the 2- to 4-minute strata; Supplementary Table S5.1). Other secondary results are in the Supplement.

## DISCUSSION

### Principal findings

In two databases, a calibrated assumption about how fast blood pressure changes did not let intermittent records decide more BP-03 classifications than the specification’s 5-minute carry-forward. Calibrating the carry-forward limit as well (post hoc) gave no consistent winner: it decided far more MOVER cases but, on average over repeated VitalDB splits, fewer than level 2. As registered for this outcome, the findings are threefold. First, the specification resolves incomplete records by conventions that differ between measures, in opposite directions for blood pressure and temperature. Second, under masking with real reading times, about one case in six remained indeterminate under each registered assumption, with the remaining errors near the threshold. Third, with real cuff records, measurement was the binding constraint: cuffs were rarely cycled after cannulation, as expected, and simulated cuff error alone pushed errors above the target. Elaborate trajectory assumptions cannot substitute for timely, accurate measurement.

### Why assumptions added little

The calibrated rate, 2.6 mmHg/min, is not a physiological limit: adjacent arterial minutes changed by more than 3 mmHg in about a third of pairs in MOVER. Because a quarter of gaps were relaxed to linear interpolation, much of what level 2 decided rested on interpolation across steep gaps, not on the rate bound; calibration still controlled the error of the rule as a whole, and a strict rate bound would have decided far fewer cases. Because the rate applies in every gap, level 2 cannot use the short gaps that carry-forward bridges, which explains its greater abstention in MOVER, where intervals were shorter.

Statistical classifiers decided more cases with exact readings, but their advantage largely disappeared with simulated patient-level offsets, which more readings do not average out.

### Measurement decides

Error control needs a reference point that makes no errors. With exact readings, making no assumption provides it; with simulated cuff error, even that point erred in 4% of cases, so a reading tolerance is required, and with a 26 mmHg tolerance almost nothing can be decided. The paired cuff records do not represent cuff-only monitoring: with an arterial line, the cuff is rarely needed. Their binary-rule misses mostly reflected timing, not cuff measurement, and their cuff–arterial differences, which partly reflect arterial error, may overstate the tolerance cuff-only records need. A margin-based schedule decided nearly all cases in simulation, but with error-free arterial values and an error among decided cases (1.2%–2.2%) above the target; it shows the value of timely readings, not that more cuff readings would suffice.

### What the binary rule hides

The binary rule decides every case and, counted as diagnostic accuracy studies count indeterminate results, looks best. The difference lies in which cases are wrong and whether they are identified: its misses included cases with more than 30 low minutes, whereas three-valued errors stayed near the threshold and indeterminate cases are named. If indeterminate cases are reviewed, three-valued reporting costs less whenever a review costs less than about one fifth of an undetected misclassification (35 fewer errors for 175 reviews at level 1).

### Who can use this approach

Calibration needs cases with both an intermittent record and a near-continuous reference, and its guarantee holds only for cases exchangeable with them. A cuff-only site cannot calibrate locally, and in our transport analysis a median Γ of 1.5, a modest unmeasured shift, broke the guarantee for half of cuff-only cases. The approach suits auditing a measure where arterial and cuff records coexist, not scoring cuff-only institutions.

### Implications for EHR-based quality measures

Specifications should state how unrecorded time is handled and report flagged, not flagged and indeterminate counts separately, as STARD already requires for indeterminate test results.[13, 24] Where both arterial and cuff values exist, the source and its coverage should be reported, because an implementation that misses the arterial source turns cannulation into missed hypotension. Thresholds that are multiples of a common documentation interval made “>15” and “≥15” diverge in the 5-minute stratum. The 5-minute credit is itself an assumption whose error differs between settings: the limit selected for 1% error was mostly 4–5 minutes in VitalDB and 8–11 in MOVER (post hoc). The same audit applies to other EHR measures and computable phenotypes[2] built on durations or time in range from intermittent observations, as for temperature and ventilation measures (Supplementary S5.4).

### Relation to prior work

Sparse measurement is known to miss hypotension and bias its quantification,[25–27] continuous monitoring reduced it in randomized trials,[28, 29] and invasive and noninvasive pressures differ during anesthesia,[30] with cuff readings higher than arterial ones at low pressures.[31] Our bounds are classical results from optimal recovery,[32, 33] and abstention with error control follows conformal selective prediction.[18, 34] A recent preprint derived three-valued bounds on threshold durations from block-summarized weather records, without calibration.[35] To our knowledge (searches to 17 December 2026), these elements have not been combined and tested for a clinical quality measure.

### Limitations

The guarantee is relative to an imperfect reference (damping, transducer level, catheter position): in-range artifacts pass the registered artifact rules, references were indeterminate in 23.5% of VitalDB and 47.8% of MOVER cases, and a waveform reference without beat detection disagreed with the numeric one on 12% of sampled labels. Masked records reproduce reading times but not reading error, and charted times may differ from measurement times. VitalDB is a single center, and cases from the same surgeon, room or day may be correlated. Calibrated parameters depend on case mix, because error is counted over all cases. Several explanatory results, and the registered repeated-split percentiles, were computed post hoc, each under a plan committed before it was run. The specification audit rests on two AI-assisted readings without the registered blind human reader. BP-03 is one measure, and later specification versions differ in detail.

## CONCLUSION

Intermittent records leave a share of BP-03 classifications undecidable. A calibrated rate assumption did not reduce it, and the carry-forward limit compatible with 1% error differed between databases (post hoc). Quality measures computed from such records should report what the record can decide, how unrecorded time is handled, and how much of the result rests on measurement coverage.

## Author contributions

H.D.: Conceptualization, Data curation, Formal analysis, Methodology, Project administration, Software, Validation, Visualization, Writing – original draft, Writing – review & editing. C.S.: Supervision, Writing – review & editing. Both authors approved the final manuscript.

## Acknowledgments

H.D. conceived, designed and directed the study, conducted and verified the analyses, and revised the manuscript, overseeing generative AI tools used as assistants: Claude and Claude Code (Anthropic) wrote the analysis and plotting code, drafted the manuscript and performed the two specification readings (Methods), and Gemini (Google) assisted with pre-submission review. H.D. checked all numbers against the analysis outputs. No patient-level data were given to AI tools, no cited reference was AI-generated, and both authors take full responsibility for the manuscript.

## Competing interests

None declared.

## Funding

This research received no specific grant from any funding agency in the public, commercial or not-for-profit sectors.

## Data availability

VitalDB is publicly available;[36] MOVER is available to researchers who sign its data use agreement.[15, 37] Analysis code and synthetic test data are available at Zenodo (https://doi.org/10.5281/zenodo.25218256), as the MOVER data use agreement requires for publicly disseminated work.

## Notes

### Competing Interest Statement

The authors have declared no competing interest.

### Clinical Protocols

https://osf.io/tj6mu

### Author Declarations

The Biomedical Ethics Committee of Anhui Medical University reviewed and approved this secondary analysis (No. 81260698). MOVER creation was approved with consent waived by the University of California, Irvine institutional review boards, and MOVER was used under its data use agreement. VitalDB collection was approved with written consent waived by the Seoul National University Hospital institutional review board (H-1408-101-605).

