## Supplementary Material for "What intermittent records can decide: a preregistered evaluation of assumptions, error control and measurement coverage for an intraoperative hypotension quality measure"

#### Contents



| Section | Content |
| --- | --- |
| S1 | Theory |
| S2 | Data, implementation and reproducibility |
| S3 | Primary quantities (Item 12) |
| S4 | Registered sensitivity analyses (Item 24) |
| S5 | Secondary and exploratory results |
| S6 | Post hoc analyses |
| S7 | Specification audit (RQ1) |
| S8 | Deviations from the registration |
| S9 | Reporting checklists |
| References | References for S1–S9 |

### Supplementary Material S1. Theory

#### S1.0 Notation

**Time and record.** Time is discretized into minutes $t = 1, \ldots, T$. The set of minutes with a reading is $O$, and the reading at minute $t \in O$ is $y_t$.

**Measure.** For a threshold $\theta$ and a duration $\ell$, let $H(x) = \#\{t : x_t < \theta\}$ be the number of low minutes of a trajectory $x$, and let $f(x) = 1\{H(x) > \ell\}$. BP-03 uses $\theta = 65$ mmHg and $\ell = 15$ minutes.

**Consistent set.** Given a rate bound $r$ (or, asymmetrically, $r\downarrow$ for falls and $r\uparrow$ for rises), a reading tolerance $\delta \geq 0$, and a plausible range $[lo, hi]$, the set of trajectories consistent with the record is

$F = \{ x : |x_t - y_t| \leq \delta$ for $t \in O$; $lo \leq x_t \leq hi$ for all $t$; $-r\downarrow \leq x_t - x_{t-1} \leq r\uparrow$ for every pair of adjacent minutes of which at least one has no reading $\}$.

Adjacent minutes that both have readings are not constrained (assumption A1 constrains only the unrecorded trajectory). With $\delta = 0$, readings are exact.

**Three-valued classification.** A case is *flagged* if $f(x) = 1$ for every $x \in F$, *not flagged* if $f(x) = 0$ for every $x \in F$, and *indeterminate* otherwise.

**Ladder.** A0 imposes only the range constraints ($r = \infty$). A1($r$) adds the rate bound, and A1($r, \delta$) additionally allows reading error up to $\delta$. Increasing $r$ or $\delta$ enlarges $F$, and $r = \infty$ recovers A0.

#### S1.1 Theorem S1 (lattice structure and tight bounds)

**(i) Lattice.** F is closed under pointwise maximum and minimum.

*Proof.* Let $x, x' \in F$ and $m_t = \max(x_t, x'_t)$. Reading and range constraints are preserved because each holds pointwise. Consider a constrained adjacent pair $(t - 1, t)$. If $m_t$ and $m_{t-1}$ come from the same trajectory, the rate constraint holds. Suppose $m_t = x_t$ and $m_{t-1} = x'_{t-1}$, so that $x_t \geq x'_t$ and $x'_{t-1} \geq x_{t-1}$. Then

$$m_t - m_{t-1} = x_t - x'_{t-1} \leq x_t - x_{t-1} \leq r\uparrow,$$

$$m_t - m_{t-1} \geq x'_t - x'_{t-1} \geq -r\downarrow.$$

The other crossing case is symmetric, and the minimum is handled in the same way. ∎

**(ii) Least and greatest elements.** If F is non-empty, its pointwise infimum L and supremum U belong to F. They can be computed in two ways.

- *Single-gap method.* Apply the closed-form envelope of Proposition S1 to each gap separately. When no gap requires relaxation (below), this gives L and U exactly. With $\delta = 0$, gaps interact only through exact readings and are therefore independent. With $\delta > 0$, setting every reading to $y - \delta$ (or $y + \delta$) leaves the difference between the two ends of every gap unchanged, so the result remains feasible and is the least (greatest) element.
- *Two-pass sweep.* Let $[b_t, B_t]$ be the pointwise bounds: $[y_t - \delta, y_t + \delta] \cap [lo, hi]$ at reading minutes and $[lo, hi]$ elsewhere. On each run of constrained minutes, compute
  - forward: $\ell_t = \max(b_t, \ell_{t-1} - r\downarrow)$, $u_t = \min(B_t, u_{t-1} + r\uparrow)$;
  - backward: $L_t = \max(\ell_t, L_{t+1} - r\uparrow)$, $U_t = \min(u_t, U_{t+1} + r\downarrow)$.

If F is non-empty, the sweep returns L and U exactly, and $L_t > U_t$ at some t if and only if F is empty. With $\delta = 0$, the two methods agree. With $\delta > 0$ and a gap that requires relaxation, the single-gap method remains valid but conservative, and the sweep is exact.

**(iii) Monotone measures.** For any measure $\Phi$ that is non-increasing in x, such as H, the minimum over F is $\Phi(U)$ and the maximum is $\Phi(L)$, and both are attained. Hence $H_{min} = \#\{t : U_t < \theta\}$ and $H_{max} = \#\{t : L_t < \theta\}$ are tight, and the three-valued classification is exactly the question of whether F decides the case.

**(iv) Range measures.** Let $G(x) = \#\{t : p \le x_t \le q\}$.

- *The upper bound is tight.* For $c \in [p, q]$, let $w_t = \max(L_t, \min(c, U_t))$. Then $w \in F$: the constant c satisfies every rate constraint ($0 \in [-r{\downarrow}, r{\uparrow}]$), so by the argument of (i), which uses only the rate constraints, they hold for w; and since $L_t \le w_t \le U_t$, the reading and range constraints also hold. Moreover, $w_t \in [p, q]$ at every minute where $[L_t, U_t]$ intersects $[p, q]$. Hence $\max G = \#\{t : [L_t, U_t] \cap [p, q] \ne \varnothing\}$.
- *The lower bound is not tight in general,* because a trajectory cannot leave the range on both sides at different minutes when the rate is bounded. Example: a gap of 12 minutes between readings of 99 (minute 0) and 66 (minute 13), $r = 3$, $[p, q] = [65, 100]$. Minute by minute, minute 1 can exceed 100 ($U_1 = 102$) and minute 12 can fall below 65 ($L_{12} = 63$), so the minute-wise bound on minutes outside the range is 2. Both cannot happen together: a fall of more than 35 mmHg would be needed in 11 minutes, whereas at most 33 is possible. The exact maximum is 1.

**(v) Additive measures: exact bounds by dynamic programming.** For measures that are sums of per-minute terms, exact bounds can be obtained by dynamic programming over a grid of values.

- *Grid rule.* Suppose the readings, $\delta$, lo, hi, the rate bounds and the thresholds are integer multiples of a unit $h$, and the per-minute term is a step function with steps on $h\mathbb{Z}$. Then a grid of step $h/2$ gives exact bounds, for strict and non-strict thresholds alike.
- *Proof sketch.* Introduce a reference node $x_0 = 0$ and write the constraints as a difference-constraint graph. Strict inequalities arise only between some $x_t$ and $x_0$, so every simple cycle passes $x_0$ at most once and contains at most two strict edges. When the original system is feasible, every simple cycle containing a strict edge has weight at least $h$. Tightening each strict edge by $h/2$ keeps every cycle weight non-negative, and shortest paths from $x_0$ then lie on $(h/2)\mathbb{Z}$.
- *Rates that are not multiples of h.* Round up to $\tilde{r} = h\lceil r/h \rceil$ and use a grid of step $h/2$; this gives a valid outer bound. Rounding only to a multiple of $h/2$ is not sufficient. Counterexample: readings 67 (minute 0) and 64 (minute 3), $r = 1.4$, and the maximum number of minutes outside [65, 66]. The exact value is 4 (for example, 67, 66.1, 64.9, 64). With $r$ rounded to 1.5 and a grid of 0.5, the result is 3, which is invalid; with $r$ rounded to 2.0 and a grid of 0.5, it is 4.
- *The grid must be compatible with r.* Both readings 92, a gap of 19 minutes, $r = 2.8$: an integer grid gives no low minute, but the true maximum is 1, because the 10th gap minute can reach $92 - 28 = 64$.
- The cost is $O(T \times \text{number of grid points})$, a few milliseconds per case. Monotone measures use the closed form and need no dynamic programming.

**(vi) Maximal coverage in the worst case.** Any procedure that is wrong for no trajectory in $F$ must abstain on every case for which both labels are consistent with $F$. Hence, under an assumption class $A$, the indeterminate cases returned by the ladder are exactly those that cannot be decided in the worst-case sense.

**Classical sources.** With $\delta = 0$ and a symmetric rate, $L$ and $U$ are the least and greatest Lipschitz extensions of McShane and Whitney (McShane 1934; Whitney 1934), truncated to [lo, hi]. Extremal values of functionals over a class of functions constrained by data are the subject of optimal recovery (Micchelli & Rivlin 1977). The lattice structure of difference and box constraints, and the computation of bounds by shortest-path relaxation, are standard in timed-automata verification and lattice optimization (Dill 1990; Topkis 1978). We make no claim of novelty for Theorem S1. Its role is to make the three-valued decision exact, so that calibration (Proposition S2) and the results on schedules and institutions (Propositions S4 and S7) rest on tight bounds.

**Verification.** Exhaustive enumeration on synthetic cases:

- *Single-gap method with $\delta > 0$.* No difference from enumeration in 2,131 cases that required no relaxation; valid in all 229 cases that required relaxation but were feasible, of which 120 were conservative.
- *Two-pass sweep.* No difference in 4,184 cases without relaxation and in 455 feasible cases with relaxation (where the single-gap method was conservative in 257); all 1,003 infeasible cases were identified.
- *One-sided measures.* No difference between interval propagation and dynamic programming in 741 synthetic cases.

- *Two-sided measures.* With readings every 10 or 15 minutes, interval propagation was conservative in roughly 60%–67% of cases. Grid steps of 1, 1/2 and 1/4 gave identical results.

#### S1.2 Proposition S1 (closed-form envelope for a single gap)

Consider a gap of $n$ minutes, with reading $a$ at minute 0 and reading $b$ at minute $n + 1$. For $k = 1, \ldots, n$,

$$L_k = \max(a - r{\downarrow}k, b - r{\uparrow}(n + 1 - k), lo), \; U_k = \min(a + r{\uparrow}k, b + r{\downarrow}(n + 1 - k), hi).$$

*Proof.* Each term is a bound implied by one end of the gap; for example, $x_k \geq b - r{\uparrow}(n + 1 - k)$ because the trajectory can rise by at most $r{\uparrow}$ per minute from minute $k$ to minute $n + 1$. Each of $L$ and $U$ changes by an amount within $[-r{\downarrow}, r{\uparrow}]$ between adjacent minutes, so both are consistent trajectories, and the bounds are attained. ∎

For a gap with a reading on one side only, only the terms from that side are used.

**Feasibility relaxation.** If $-r{\downarrow}(n + 1) \leq b - a \leq r{\uparrow}(n + 1)$ fails, the readings at the two ends of the gap require a faster change than the stated rate allows. The rate in the violated direction is then raised, for that gap only, to the smallest feasible value, $|b - a|/(n + 1)$; with a symmetric rate, $r_{eff} = \max(r, |a - b|/(n + 1))$. The envelope for the raised rate has zero width: $L_k = U_k$ for every $k$, the straight line between $a$ and $b$. It therefore gives no bound on the true trajectory in that gap, and within such gaps level 2 amounts to linear interpolation. Because $r_{eff}$ is non-decreasing in $r$, the monotonicity required by Proposition S2 is preserved, so the calibration guarantee, which rests on exchangeability rather than on the rate assumption, is unaffected. Theorem S1 describes the feasible set under the stated rate; it is conditional on that rate holding, which the calibrated value of r does not claim.

#### S1.3 Proposition S2 (monotonicity and validity of conformal risk control)

**Monotonicity.** Along a parameter path on which $F$ only grows ($r$ and $\delta$ non-decreasing), the interval $[H_{min}, H_{max}]$ only widens. Hence a case that is indeterminate under a smaller parameter remains indeterminate under a larger one, and a decision made under a larger parameter is unchanged under a smaller one. The per-case loss

$$\ell_i(\lambda) = 1\{\text{case i is decided under } \lambda \text{ and the decision differs from the reference}\}$$

is therefore non-increasing along the path.

**Denominator.** The controlled quantity is the proportion of **all** cases that are decided wrongly. The error rate among decided cases is not monotone in the parameter and is not controlled. Example: case 1 is decided wrongly for $\lambda < 5$; case 2 is decided correctly for $\lambda < 2$ and is indeterminate for $\lambda \geq 2$. The error rate among decided cases is 50% at $\lambda = 1$ and 100% at $\lambda = 3$. We report this rate descriptively; it was not a registered target. Because it is not monotone in the parameter, controlling it would need a method for non-monotone risks, such as Learn-then-Test, which this study used only for the all-case error (Table S4.1, analyses 2 and 12).

**End point.** The path must end at a parameter for which every case has zero loss: no rate assumption ($r = \infty$) and, where a tolerance is used, $\delta = \infty$. With accurate readings and a true trajectory in [lo, hi], every decision under A0 is correct. In the paired analysis, $\delta$ is fixed at a training-fold quantile and cuff error may exceed it, so the path is closed at $(\infty, \infty)$.

**Validity.** Let calibration cases and a new case be exchangeable, and choose on a grid

$$\hat{\lambda} = \min\{ \lambda : (n/(n + 1)) \cdot (1/n) \Sigma_i \ell_i(\lambda) + 1/(n + 1) \leq \alpha \}.$$

Because the loss is bounded by 1, non-increasing in $\lambda$, and zero at the end point, conformal risk control (Angelopoulos et al. 2024) gives $E[\ell_{n+1}(\hat{\lambda})] \leq \alpha$. ∎

**Scope.**

- *Learned rates* $r_g = \lambda \cdot \hat{q}_{0.9}$: each gap’s rate is non-decreasing in $\lambda$, and remains so after feasibility relaxation, so $F$ grows with $\lambda$.
- *Forecast envelopes* with a fixed center and width multiplied by $\lambda$ are nested.
- *Bias correction* is applied as a fixed preprocessing step fitted in the training fold and does not enter the calibration path, because moving the center and the width together can break monotonicity.

#### S1.4 Proposition S3 (margin law)

If both readings bounding a gap equal $\theta + m$ with $m > 0$, and lo is not binding, the minutes that can be low are the integers $k$ with $m/r < k < n + 1 - m/r$, roughly $\max(0, n + 1 - 2m/r)$ minutes. In particular, if $n + 1 \leq 2m/r$, the gap cannot contain a low minute. When the two readings differ, $m$ is replaced by the margin of each end.

#### S1.5 Propositions S4 and S4′ (schedules that guarantee decidability)

**Proposition S4.** If a reading $a \geq \theta$ is taken at minute $t$ and the next reading is taken within $d \leq \lfloor (a - \theta)/r \rfloor + 1$ minutes, then under $A1(r)$ no minute between the two readings can be below $\theta$.

*Proof.* For $1 \leq j \leq d - 1$, $x_{t+j} \geq a - rj \geq a - r\lfloor (a - \theta)/r \rfloor \geq \theta$. ∎

*Corollary (margin rule).* Take the next reading after $d(a) = \mathrm{clip}(\lfloor (a - \theta)/r_p \rfloor + 1, 1, d_{max})$ minutes, and after 1 minute when $a < \theta$.

**Proposition S4′ (slack rule).** Follow the margin rule until the number of recorded low minutes reaches $\ell + 1$ (with $\delta > 0$, count only readings with $y + \delta < \theta$); thereafter read every $d_{max}$ minutes. From that point the case is flagged under every r, because the recorded low readings are certain. The indeterminate proportion is therefore the same as under the margin rule, with fewer readings.

A rule that also stops when “recorded low minutes + remaining minutes $\leq \ell$” is not used, because the remaining duration of surgery is not known in advance.

**Synthetic results** (single split, $\alpha = 1\%$):

| $r_p$ (mmHg/min) | Margin rule: readings per hour | Slack rule: readings per hour | Indeterminate (both rules) |
| --- | --- | --- | --- |
| 2.5 | 17.3 | 15.0 | 4.5% |
| 3 | 17.8 | 15.4 | 2.9% |
| 4 | 19.5 | 16.5 | 2.8% |
| 6 | 23.5 | 19.5 | 0.0% |

**Clinical caveat.** These schedules describe the minimum additional measurement needed to make a measure decidable. They are not monitoring protocols. A patient who meets the flagging criterion may need closer monitoring; measurement frequency remains a clinical decision and never falls below the standard of one reading every 5 minutes.

#### S1.6 Proposition S5 (threshold–interval aliasing)

**Setting.** Readings are taken every k minutes, with k not above the carry-forward limit c. Each reading is credited with k minutes, except the last reading in the window, so the specification count is $H_{spec} = k \cdot N_{low}$, where $N_{low}$ is the number of low readings.

**Statement.**

1. “$H > \ell$” holds if and only if $N_{low} \geq \lfloor \ell/k \rfloor + 1$; “$H \geq \ell$” holds if and only if $N_{low} \geq \lceil \ell/k \rceil$.

2. If $k$ does not divide $\ell$, the two readings of the rule give identical classifications. If $k$ divides $\ell$, they differ exactly in cases with $H_{spec} = \ell$.

3. Define the *effective threshold* as the midpoint between the largest passing and the smallest failing count, expressed in minutes. It is $k(\lfloor \ell/k \rfloor + ½)$ for “$> \ell$” and $k(\lceil \ell/k \rceil - ½)$ for “$\geq \ell$”. For $k = 5$ and $\ell = 15$, these are 17.5 and 12.5 minutes; in general they lie within $k/2$ of $\ell$.

4. Relative to the minute-level effective threshold of the “$> \ell$” rule, $\ell + ½$, the offset is $\Delta = k(\lfloor \ell/k \rfloor + ½) - (\ell + ½)$. For $\ell = 15$: $\Delta = 0, -0.5, 1, -1.5$ and $2$ minutes for $k = 1, 2, 3, 4$ and $5$. For $k = 2$ and $4$, which do not divide 15, the two readings of the rule coincide (statement 2), and their effective thresholds are equal (15 and 14 minutes).

*Proof.* Statement 1 follows from $k \cdot N_{low} > \ell \Leftrightarrow N_{low} > \ell/k$, and $k \cdot N_{low} \geq \ell \Leftrightarrow N_{low} \geq \ell/k$. If $k$ does not divide $\ell$, $\lfloor \ell/k \rfloor + 1 = \lceil \ell/k \rceil$; otherwise the two thresholds differ by one reading, at $N_{low} = \ell/k$. Statements 3 and 4 follow by substitution. ∎

**Remark on the definition.** Defining the effective threshold as the time of the smallest failing count instead gives offsets in $[0, k)$, up to almost a full interval. We use the midpoint definition throughout.

**Precedent.** In single-channel recordings, when dwell times are integer multiples of the sampling interval, “$<$” and “$\leq$” dead-time thresholds cannot be distinguished (The & Timmer 2006).

#### S1.7 Proposition S6 (setting-type variables)

Let a setting be piecewise constant, with values a and b at the two ends of a gap of n minutes and at most c changes within the gap. The tight bounds on the total S over the gap are:

- $c = 0$: $a = b$ is required, and $S = n \cdot a$;
- $c = 1$: $S \in [n \cdot \min(a, b), n \cdot \max(a, b)]$;
- $c \geq 2$: $S \in [n \cdot lo, n \cdot hi]$, the same as with no assumption.

#### S1.8 Propositions S7 and S7′ (institution level)

**Proposition S7 (expectation).** For N cases, let $P_{lo}$ be the proportion decided as not flagged, and $P_{hi}$ the proportion decided as not flagged or left indeterminate. With an expected error proportion of at most $\alpha$ under conformal risk control, the expected attainment proportion P satisfies $E[P] \in [E[P_{lo}] - \alpha, E[P_{hi}] + \alpha]$.

*Proof.* A case counted in $P_{lo}$ is truly not flagged unless it is a wrong decision; a truly not-flagged case is counted in $P_{hi}$ unless it is wrongly decided as flagged. Hence $P_{lo} - Err \leq P \leq P_{hi} + Err$, where Err is the error proportion, and taking expectations gives the result. ∎

**Proposition S7′ (high probability).**

1. On the calibration set, Learn-then-Test selects $\hat{\lambda}$ such that, with probability at least $1 - \delta_{cal}$, the error proportion is at most $\bar{\alpha}$.
2. Given $\hat{\lambda}$, the per-case indicators (decided not flagged; decided not flagged or indeterminate) are independent and identically distributed within an institution. Stoye’s

method (Stoye 2009) then gives a $1 - \beta$ confidence interval for $[E[P_{lo}] - \bar{\alpha}, E[P_{hi}] + \bar{\alpha}]$, with uniform coverage even when the interval width approaches 0.

3. Combining the two, coverage is at least $1 - \delta_{cal} - \beta$.
4. Two institutions are ranked only if their confidence intervals do not overlap; otherwise we report that the records cannot decide which is better.

Conditioning on $\hat{\lambda}$ avoids the dependence that a shared calibrated parameter would otherwise introduce between cases, which a direct application of Imbens–Manski intervals (Imbens & Manski 2004) would ignore.

**Contrast.** Sampling error makes institutional rankings unreliable (Goldstein & Spiegelhalter 1996). Insufficient records can make a ranking undecidable even with unlimited sample size.

#### S1.9 Remarks

**Remark A (two senses of irreducible indeterminacy).**

1. *Worst case.* Under an assumption class A, the proportion computed by the ladder (Theorem S1(vi)). This is exact and provable.
2. *Average case.* At an error proportion of at most $\alpha$, the abstention rate of Chow’s optimal reject rule (Chow 1970), which depends on the true posterior $P(\text{flagged} \mid \text{record})$. It can only be estimated with a model; no distribution-free statement is possible. A black-box classifier with abstention gives an achieved coverage, and so an upper limit for this lower bound. In synthetic data, the black-box benchmark left 9.0%–10.3% indeterminate, the learned-rate ladder 10.2%, and the global-rate ladder 14.7%.

**Remark B (a two-point lower bound).** Suppose a family contains two processes, $P_0$ never flagged and $P_1$ always flagged, and a rule outputs not flagged, flagged or abstain with probabilities $(q_0, q_1, q_{abs})$ given the record Y. If the error is controlled under both, $E_{P_0}[q_1] \le \alpha$ and $E_{P_1}[q_0] \le \alpha$, then by the definition of total variation

$E_{P_0}[q_0] \le E_{P_1}[q_0] + TV \le \alpha + TV$, and likewise $E_{P_1}[q_1] \le \alpha + TV$,

where $TV = TV(P_0^Y, P_1^Y)$. Hence, under the mixture $½(P_0 + P_1)$, the abstention rate is at least $1 - 2\alpha - TV$. With independent Gaussian reading error $N(0, \sigma^2)$ and trajectories differing by $\Delta x$ at each of $|O|$ readings, Pinsker’s inequality gives $TV \le \sqrt{|O|} \cdot \Delta x/(2\sigma)$. When the two processes produce identical records, $TV = 0$ and the bound is $1 - 2\alpha$ (Tsybakov 2009, ch. 2). Records that are nearly indistinguishable but carry opposite labels therefore force any method to abstain often.

**Remark C (time in therapeutic range).** Time in range (for example INR 2–3) is a two-sided range measure. By Theorem S1(iv), the interval method gives a tight upper bound and a valid but possibly conservative lower bound; exact lower bounds use dynamic programming. In synthetic data, the upper bound never differed from the exact value; the lower bound was conservative in 8/50, 22/148 and 261/398 cases in three settings, but the three-valued classification changed in at most one case. Refining the grid from 0.01 to 0.0025 did not change the results.

#### S1.10 Correspondence with code

| Result | Code (path from the repository root) | Check |
| --- | --- | --- |
| Proposition S1; Theorem S1(ii)–(iii), $\delta = 0$ | `py/ladder/ladder.py` (`gap_envelopes`, `level2_bounds`); R implementation `py/ladder/ladder.R`; tests `py/ladder/test_ladder.py`, `py/ladder/test_ladder.R` | No mismatch against exhaustive enumeration (374 single-gap problems and whole cases); R implementation passed 278 of 278 test cases |
| Theorem S1, $\delta > 0$ | `py/ladder/ladder_ext.py` (`level2_bounds_delta`); test `py/ladder/test_delta_sharp.py` | Section S1.1 (2,823 synthetic cases) |

| Result | Code (path from the repository root) | Check |
| --- | --- | --- |
| Two-pass sweep | `py/ladder/twopass.py` (`twopass_bounds`, `hybrid_bounds`); `py/ladder/twopass_crc.py` | Section S1.1; after calibration, a hybrid of the sweep and the single-gap method gave the same error and indeterminate proportion as the single-gap method in four synthetic settings (the sweep alone did not) |
| Theorem S1(iv)–(v) | `py/ladder/dp_engine.py` (`dp_bounds`); `py/ladder/grid_convergence.py`; `py/ladder/dp_grid_rule.py` | Section S1.1 |
| Proposition S2 | `py/ladder/ladder.py` (`crc_choose`); `py/ladder/ladder_ext.py` (`crc_path`); registered analyses: `py/paper2/p2_calib.py` (`crc_index`) | No violation of monotonicity along the calibration paths in a synthetic check (one split; four settings, three methods) |
| Propositions S4, S4′ | `py/ladder/schedule2.py`; `py/ladder/slack_schedule.py` (option `--no-remaining`); registered RQ11: `py/paper2/l3c_schedule.py` | Table in S1.5 |
| Proposition S5 | `py/ladder/alias.py` | Synthetic aliasing table |
| Proposition S6 | `py/ladder/ext_settings_ttr.py` | Synthetic data |
| Propositions S7, S7′ | `py/ladder/hospital.py`; Stoye interval: `py/paper2/l3c_institution.py` (`stoye_interval`) | Synthetic data; unit tests `py/paper2/tests/test_l3c_institution.py` |
| Remark A | `py/ladder/chow_benchmark.py`; registered benchmark: `py/paper2/l3c_blackbox.py` | Synthetic data (300 splits) |
| Remark C | `py/ladder/ttr_dp_check.py` | Numbers in Remark C |

All checks used synthetic data or exhaustive enumeration. `py/ladder/` is identical at the frozen tag (`l3a-freeze-r1`) and the registered-run tag (`l3b-code-r3`); files named `l3c_*` exist only at the registered-run tag.

### Supplementary Material S2. Data, implementation and reproducibility

#### S2.1 Data access

- VitalDB numeric tracks were obtained through the VitalDB Web API, and clinical information from PhysioNet (Lee et al. 2022; Lee & Jung 2022). Waveform files

(`SNUADC/ART`) were downloaded for 1,040 cases, one of which could not be read; the registered waveform sensitivity analysis (item 15) used 200 main-split test cases drawn with seed 30101.

- MOVER was used under its data use agreement and processed only on the first author’s computer. Only aggregates left that computer; counts of 1–10 are shown as <11, and a proportion or count from which such a count could be recovered is shown as a bound (for 1,688 test cases, <0.0065, that is, <11/1,688).

#### S2.2 Study flow, notes to Table 1

- 3,641 arterial-track cases = 3,453 with at least 10 valid reference minutes in the window + 188 without; 3,641 + 2,331 cuff-only + 4 with neither = 5,976.
- Systolic–diastolic artifact rule (registered count of cases in each situation): among the 3,641 arterial-track cases, systolic and diastolic values were recorded at the same time as every arterial MAP sample within 20–200 mmHg in 10 cases, as some of them in 3,458 and as none in 173 (counted over the whole arterial track); where they were not, only the MAP rules applied, as registered.
- Arterial tracks: the registration’s 3,654 cases are those of the 5,989 adults under general anesthesia whose track list includes an arterial MAP track, before the 13 registered exclusions; 3,641 study-population cases had a readable arterial MAP track.
- Tracks with two files: 27 case–track pairs (18 temperature, 9 infusion pump; none for blood pressure or companion signals) were treated as absent, as registered. The 18 temperature pairs are among the 170 cases without a temperature track in the analysis of TEMP-03 on actual records.

- MOVER: 7,975 repetition cases = 16 without a window with at least 10 valid reference minutes + 3,805 with an indeterminate reference + 4,154 with a determinate reference (main split: 1,688 test cases; training and calibration together 2,466, split by patient). The registered run reports 7,975, 16 and 4,154; 3,805 is their difference, because the frozen code labels every case with a window as flagged, not flagged or indeterminate, and the repetition uses the determinate cases.
- MOVER rows of Supplementary Tables S5.1 and S5.3 (H1, H2 and RQ2) cover the whole case pool of the earlier study (main text, reference 6): 49,956 anesthetics, 9,095 with an arterial line and 40,861 without, as registered for H1 and H2. Donor cases (38,024) and repetition cases (7,975) come from the same pool but lie outside that study’s cohorts, so both sets are smaller.
- The descriptive analysis of actual records (RQ2, Supplementary Table S5.3) counts 187 arterial-track cases without any valid arterial minute in the window as “other”; the 1-case difference from 188 is a case with 1–9 valid minutes (confirmed with the frozen functions).
- Weighting covariates (H-D0, H-D) were handled as registered: ASA physical status missing as its own category; 407 cuff-only cases without a cuff reading in the first 30 minutes had the cuff covariates filled as registered.

#### S2.3 Code, runs and software

- Registration: osf.io/tj6mu, registered 29 November 2026, 14:10 (UTC+8). Code for the hypotheses and the registered sensitivity analyses (H-A to H-D, H1, H2, Item 24) was frozen at commit 1226b6a (tag `l3a-freeze-r1`). Code for the descriptive and exploratory parts (RQ1, RQ2, RQ7, RQ9–RQ11, Item 25), with the run and figure scripts, was completed on synthetic data before registration at commits ed8155a (tag `l3c-code-r1`) and 8f37a2b (tag `l3d-code-r2`) and attached to the registration as a second archive. The registered run used tag `l3b-code-r3` (commit 7cbc241); before every start, its run script checked that the files of the first two tags were unchanged. Later code changes were data readers (the waveform reader and the MOVER case filter of Supplementary S8, items 1 and 2), orchestration and output wording, plus diagnostic scripts and tests; no code that computes RQ1, RQ2, RQ7, RQ9–RQ11 or Item 25 changed. Because of the case filter, the MOVER side of RQ10 used the repetition cases that remained after it (Supplementary S8, item 2).

- Every result was computed in two runs required to be byte-identical; under the registered rule, a third run is made if they differ and the result shared by two identical runs is used. The registered run had no discrepant run and no third run; the run script recorded one retry after a crash, which it counts separately from discrepant runs. Post hoc steps followed the same rule, each with its own plan tag, code tag and adopted-output tag (Supplementary S6.1). In post hoc step 5 the console output of the second run contained two additional worker-process warnings; a third run was byte-identical to the first, the report was identical in all three, and the first run was adopted.

- Software. Registered analyses: Python 3.13.17 with the package versions fixed in `py/requirements_lock.txt` of the repository; R 4.6.1 with data.table 1.18.6.1 and digest 0.6.39. Post hoc analyses: a separate Python environment that added the Explainable Boosting Machine (interpret 0.7.8), with numpy 2.5.5, scipy 1.18.1, pandas 3.1.1 and scikit-learn 1.9.1; its full package list is in `runs/posthoc/env/`. The packages common to both environments have identical versions. Computer: Windows laptop, Intel Core i9-13980HX (24 cores), 16 GB memory.

**Table S2.1.** Random seeds.

| Use | Seed | Fixed in |
|---|---|---|
| Donor draw for S2 (MOVER reading times) | 20261129 | Registration |
| Training fold | 20261130 | Registration |
| Main calibration/test split | 20261201 | Registration |
| Repeated splits b = 1, …, 200 | 10000 + b | Registration |
| Patient-level bootstrap (2,000 resamples) | 20261202 | Registration |
| Ten independent donor draws (sensitivity analysis 14) | 30001–30010 | Registration |
| Waveform subset of 200 test cases (sensitivity analysis 15) | 30101 | Registration |
| Level 3 (Ornstein–Uhlenbeck bridge) | 30301 | Frozen code |
| Simulated cuff error, primary model (sensitivity analysis 5; post hoc D8 primary model) | 30503 | Frozen code |
| Post hoc c (i): cross-validation folds of the L1 logistic model | 30121 | Post hoc code, before real data |
| Post hoc c (ii): Explainable Boosting Machine | 30122 | Post hoc code, before real data |
| Post hoc e4: 70/30 split, folds and gradient boosting of the quantile models | 30123, 30124, 30125 | Post hoc code, before real data |
| Post hoc e5: bootstrap of the intraclass correlation | 30126 | Post hoc code, before real data |
| Post hoc D8: two-level and third error models | 30501, 30502 | Plan version 2.3 |
| Post hoc D8: model 3b | 30503 | Plan version 2.3 |

Per-case random streams are `default_rng([seed, crc32(case id)])`, as in the registered code. Because model 3b uses the primary model’s seed 30503, the two share each case’s random stream and are not independent replicates (Supplementary S6.2.8). Post hoc step 6 introduced no new random process.

- Suspected hardware fault: during synthetic testing, repeated generation of seeded synthetic data occasionally differed between runs, and a hardware fault was not excluded (registration Item 23). Analyses of fixed inputs, including every real-data analysis, were byte-identical across runs.

#### S2.4 Details of the reference and methods

- Reference minutes: the median of valid arterial samples, with the 2020 MPOG artifact rules (systolic − diastolic ≥ 5 mmHg and MAP ≥ 10 mmHg) and a valid range of 20–200 mmHg; a minute with fewer than half of its samples valid was missing.
- Cuff readings (VitalDB), as registered: cuff tracks repeat the last value every 2 seconds, so a new reading started at a row where the mean pressure, or the systolic or diastolic pressure where recorded, differed from the previous row, and was timed at that row. Consecutive identical readings cannot be separated and were counted once, which can only undercount readings. A recent VitalDB analysis also took cuff readings from value changes (Zhang et al. 2026).
- Companion signals for the learned rate (H-C′): heart rate, end-tidal $CO_2$, anesthetic concentration, PEEP and oxygen saturation.
- Rate of change of the reference: about a third of adjacent arterial minutes in MOVER changed by more than 3 mmHg, and the 99.9th percentile of minute-to-minute change in VitalDB was 70 mmHg/min.

### Supplementary Material S3. Primary quantities (registration Item 12)

**Table S3.1.** VitalDB, S2, main-split test set ($n = 1,055$). Error proportion uses all cases as denominator.

| Method | Error (95% CI) | Indeterminate | Error among decided | False flags | Missed flags |
|---|---|---|---|---|---|
| Specification binary | 0.0455 (0.0345–0.0598) | 0.0000 | 0.0455 | 7 | 41 |
| Level 1 (carry 5) | 0.0123 (0.0072–0.0210) | 0.1659 | 0.0148 | 7 | 6 |
| Level 1 (no carry) | 0.0000 (0.0000–0.0036) | 0.9071 | 0.0000 | 0 | 0 |
| Level 2, global ($r = 2.6$) | 0.0152 (0.0094–0.0245) | 0.1820 | 0.0185 | 2 | 14 |
| Level 2, learned ($\lambda = 0.3$) | 0.0085 (0.0045–0.0161) | 0.1896 | 0.0105 | 0 | 9 |
| Level 2, learned + companion ($\lambda = 0.3$) | 0.0085 (0.0045–0.0161) | 0.1820 | 0.0104 | 0 | 9 |
| Level 3, OU bridge ($p = 0.930$) | 0.0161 (0.0101–0.0257) | 0.1498 | 0.0190 | 14 | 3 |

**Table S3.2.** Level 2 (global) by distance of the nearest reading from 65 mmHg, test set.

| Distance (mmHg) | n | Error | Indeterminate |
|---|---|---|---|
| <5 | 870 | 0.0161 | 0.2115 |
| 5–10 | 97 | 0.0103 | 0.0619 |
| ≥10 | 88 | 0.0114 | 0.0227 |

**Table S3.3.** Trade-off path of level 2 (global), test set ($r$ = 0.5–4.0 in steps of 0.5, then 5.0, 6.0, 6.5, 8.0, 10.0 and the end point; the full 97-point path is plotted in Figure 2).

| r (mmHg/min) | Error | Indeterminate |
|---|---|---|
| 0.5 | 0.0502 | 0.0227 |
| 1.0 | 0.0445 | 0.0540 |
| 1.5 | 0.0284 | 0.0967 |
| 2.0 | 0.0180 | 0.1412 |
| 2.5 | 0.0152 | 0.1735 |
| 3.0 | 0.0104 | 0.2199 |
| 3.5 | 0.0085 | 0.2645 |
| 4.0 | 0.0047 | 0.3062 |
| 5.0 | 0.0028 | 0.3915 |
| 6.0 | 0.0009 | 0.4825 |

| r (mmHg/min) | Error | Indeterminate |
| --- | --- | --- |
| 6.5 | 0.0000 | 0.5318 |
| 8.0 | 0.0000 | 0.6370 |
| 10.0 | 0.0000 | 0.7336 |
| ∞ (no rate assumption) | 0.0000 | 0.9071 |

Level 1 (carry 5) lies at error 0.0123 and indeterminate 0.1659; on the full path, error 0.0123 is reached between r = 2.8 (0.0142 / 0.1924) and r = 2.9 (0.0104 / 0.1991), at 0.1958 indeterminate by linear interpolation.

**Table S3.4.** Repeated splits (Item 19): mean over the 200 registered splits, with 2.5th and 97.5th percentiles. The registered run reported the means; the percentiles were computed post hoc from the per-split values of the frozen code (step 6, E5; deviation 4 in S8).

| Analysis | Test error: mean (2.5th–97.5th percentile) | Indeterminate: mean (2.5th–97.5th percentile) |
| --- | --- | --- |
| VitalDB, level 2 global (H-A) | 0.0086 (0.0029–0.0190) | 0.2040 (0.1575–0.2492) |
| MOVER, level 2 global (H-A repetition) | 0.0092 (<0.0065–0.0165) | 0.2244 (0.2005–0.2431) |
| VitalDB, level 2 with tolerance (H-B, paired cases) | 0.0013 (0.0000–0.0024) | 0.9824 (0.9766–0.9883) |

The three means printed by the registered run (VitalDB error 0.0086, MOVER error 0.0092, H-B indeterminate 0.9824) were reproduced exactly; the other three means were not printed by the registered run and could not be checked against it.

### Supplementary Material S4. Registered sensitivity analyses (Item 24)

**Table S4.1.** Main-analysis value in brackets. Error / indeterminate on the VitalDB S2 test set unless stated.

| # | Analysis | Result |
| --- | --- | --- |
| 1 | $\alpha$ = 2%; $\alpha$ = 5% | r = 1.9: 0.0180 / 0.1175; r = 0.6: 0.0483 / 0.0275 [r = 2.6: 0.0152 / 0.1820] |
| 2 | Learn-then-Test ($\delta_{cal}$ = 0.1) | r = 3.0: 0.0104 / 0.2199 |

| # | Analysis | Result |
| --- | --- | --- |
| 3 | Cross-database calibration: VitalDB → MOVER; MOVER → VitalDB | <0.0065 / 0.2222; 0.0142 / 0.1886 [MOVER own: <0.0065 / 0.2281] |
| 4 | “≥15” reading of the threshold | 0.0147 / 0.1732 |
| 5 | Cuff error Normal(−1.92, 13.69) added | S2: 0.0398 / 0.7147; S1 and S3 conditions in Table S4.2 |
| 6 | Level 3 random-walk bridge | 0.0171 / 0.1536 [OU 0.0161 / 0.1498] |
| 7 | Reference by last value; interpolated reference | 0.0137 / 0.1644; 0.0152 / 0.2036 |
| 8 | Mondrian calibration: dominant interval; distance from threshold | 0.0123 / 0.2815; 0.0133 / 0.3488 |
| 9 | Learned rates: quantile 0.8; 0.95; monotone; asymmetric | 0.0095 / 0.1848; 0.0085 / 0.2123; 0.0095 / 0.1791; 0.0076 / 0.1801 [q0.9: 0.0085 / 0.1896] |
| 10 | Forward–backward envelopes at $\delta > 0$ (H-B) | 0.0012 / 0.9838 (no change) |
| 11 | Cuff-bias correction ($\delta = 22.98$) (H-B) | 0.0000 / 0.9861 |
| 12 | Two-dimensional Learn-then-Test (H-B) | 0.0000 / 1.0000 |
| 13 | $\Gamma$ sensitivity (H-D, weighted, sicker): mean target error at $\Gamma = 1, 1.5, 2, 3$ | 0.0013, 0.0000, 0.0000, 0.0000; cuff-only indeterminate 0.9734 ($\Gamma = 1$), 0.9940 ($\Gamma = 3$) |
| 14 | Ten donor draws (seeds 30001–30010): ranges | error 0.0066–0.0161; level-2 indeterminate 0.1545–0.2095; level-1 indeterminate 0.1507–0.1915 |
| 15 | Waveform reference, 200 test cases | 0.0650 / 0.2050 |
| 16 | Indeterminate-reference cases included with worst-case loss: error at main r; recalibrated | 0.1500; $r = 8.2$: 0.0080 / 0.7297 |
| 17 | BP-03 exclusions (baseline MAP < 60 mmHg; liver or lung transplantation) | 0.0164 / 0.1887 (test n = 917) |
| 18 | S2 with random alignment shift | 0.0133 / 0.1791; level 1 indeterminate 0.1801 |

Item 17: the registration listed 105 transplant cases, counted in the study population of 5,976 (98 liver and 7 lung transplantations); the run applied the exclusion to the 2,640 reference-determinate arterial cases, of which 98 were transplant cases. Of the 2,640, 290 had a baseline MAP below 60 mmHg and 24 met both criteria; no baseline was missing. Analyses 4 and 7 recalibrated $r$ by conformal risk control rather than keeping $r = 2.6$. Analysis 4 and the last-value reference of analysis 7 used the main-split calibration and test cases whose label was determinate under that reading; the interpolated reference of analysis 7, under which every case is determinate, re-split all arterial cases with a window, including those with an indeterminate

reference, with the registered seed, so its test set differs from the main one (compare post hoc b3, Supplementary S6.2.3).

**Table S4.2.** Sensitivity analysis 5, other conditions (error / indeterminate, without → with cuff error).

| Condition | Without error | With error |
| --- | --- | --- |
| S1, k = 2 | 0.0095 / 0.0550 | 0.1649 / 0.4559 |
| S1, k = 3 | 0.0133 / 0.0891 | 0.0635 / 0.6256 |
| S1, k = 4 | 0.0104 / 0.1583 | 0.0313 / 0.7384 |
| S1, k = 5 | 0.0104 / 0.2095 | 0.0076 / 0.8237 |
| S3 margin, $r_p$ = 2.5 | 0.0095 / 0.0398 | 0.0673 / 0.5393 |
| S3 margin, $r_p$ = 6 | 0.0095 / 0.0095 | 0.1668 / 0.4246 |
| S3 slack, $r_p$ = 2.5 | 0.0095 / 0.0398 | 0.0673 / 0.5592 |
| S3 slack, $r_p$ = 6 | 0.0095 / 0.0095 | 0.1668 / 0.4370 |

### Supplementary Material S5. Secondary and exploratory results

#### S5.1 Paired records (H-B), learned rates (H-C, H-C′) and transport (H-D0, H-D)

- H-B (δ = 26.0 mmHg; 863 paired test cases): binary-rule error 0.3708 (95% CI 0.3392–0.4035); level 1 error 0.0070 (0.0032–0.0151); level 2 with tolerance indeterminate 0.9838 (repeated-split mean 0.9824; 2.5th–97.5th percentiles 0.9766–0.9883, computed post hoc); difference from H-A 0.8018. The registered summary of cuff intervals gave a median of 2.0 minutes in both paired and cuff-only cases; its decomposition by time since arterial cannulation is in S6.
- H-C: learned − global indeterminate 0.0076 (95% CI −0.0076 to 0.0237); not supported. H-C′: companion − record-only −0.0076 (−0.0190 to 0.0038); not supported. Near-threshold stratum (≥2 readings 63–67 mmHg; 645 test cases): −0.0062.

- H-D0: summary ratio 0.6008 (95% CI 0.2581–1.1713), strata $\Delta t = 2$ and 3 minutes; by the rule fixed in advance, the check supports transport. Breaking $\Gamma$ (per case, the smallest $\Gamma$ on the grid 1.00, 1.05, …, 3.00 at which the parameter chosen by weighted calibration at $\Gamma = 1$ no longer meets the $\Gamma$-robust bound) in 2,331 cuff-only cases: median 1.50 (IQR 1.00–2.20); ≤1.5 in 51.2%, ≤2 in 69.8%. Cuff-only indeterminate at $\Gamma = 1, 1.5, 2, 3$: 0.9734, 0.9858, 0.9893, 0.9940.
- H-D (simulated selection within paired cases; mean over 200 repetitions): toward sicker, unweighted 0.0029, weighted 0.0013, oracle 0.0021; toward less sick, 0.0002 in all three. Prediction 1 (unweighted error $> \alpha$ under at least one mechanism) failed; prediction 2 held; H-D not supported.

#### S5.2 Aliasing (H1, H2) and the Eddington-type decomposition

**Table S5.1.** MOVER cuff strata by modal interval, whole case pool of the earlier study (49,956 anesthetics; Supplementary S2.2; counts of 1–10 shown as <11).

| Stratum (min) | n | p(>15) | p(≥15) | p(count = 15) |
| --- | --- | --- | --- | --- |
| 1 | 299 | 0.214 | —* | —* |
| 2 | 4,461 | 0.201 | 0.216 | 0.015 |
| 3 | 18,049 | 0.200 | 0.216 | 0.015 |
| 4 | 3,777 | 0.199 | 0.211 | 0.012 |
| 5 | 13,853 | 0.205 | 0.230 | 0.026 |
| ≥6 | 422 | 0.142 | 0.185 | 0.043 |
| Arterial | 9,095 | 0.484 | 0.503 | 0.019 |

*Not shown: with p(>15), either value would reveal a count of 1–10.

H1 (p(count = 15) larger in each qualifying 3- or 5-minute stratum than in each qualifying 2- or 4-minute stratum) met its registered criterion on point estimates; the 3-minute stratum did not differ from the 2-minute stratum (0.0153 vs 0.0146; $P = 0.70$) and differed from the 4-minute stratum only weakly ($P = 0.11$), whereas the 5-minute stratum stood out ($P < 0.001$ against both) (two-proportion z tests, post hoc, not adjusted). H2 was not supported (5-minute stratum $p(>15)$ 0.205 vs mean 0.1936 over qualifying cuff strata).

**Table S5.2.** Eddington-type decomposition (VitalDB test set, S1). Observed: flagged proportion under masking minus reference flagged proportion; predicted: $-\Delta \cdot f - (\sigma^2/2) \cdot f'$ at 15.5.

| k | Δ | Observed (95% CI) | Predicted (95% CI) | Intervals overlap |
|---|---|---|---|---|
| 2 | −0.5 | −0.0085 (−0.0161 to −0.0019) | 0.0050 (0.0037 to 0.0063) | No |
| 3 | 1.0 | −0.0303 (−0.0413 to −0.0190) | −0.0122 (−0.0149 to −0.0093) | No |
| 4 | −1.5 | −0.0057 (−0.0152 to 0.0038) | 0.0148 (0.0110 to 0.0189) | No |
| 5 | 2.0 | −0.0540 (−0.0697 to −0.0401) | −0.0250 (−0.0313 to −0.0187) | No |

The predicted and observed values did not agree for any k; observed values were negative throughout, which the first-order prediction does not capture. Reading of the result (post hoc, descriptive as registered): the observed value was below the predicted value at every k, by 0.0135, 0.0181, 0.0205 and 0.0290 for k = 2, 3, 4 and 5, a gap that grew with the reading interval. This is consistent with short low episodes between readings being missed, which the prediction, built only from the shift and spread that k-minute readings add to measured durations, does not include. The alternation between odd and even k followed the prediction in direction and approximately in size (k = 3 minus k = 2: observed −0.0218, predicted −0.0172; k = 5 minus k = 4: observed −0.0483, predicted −0.0398). These differences were not tested.

#### S5.3 Dependence on the handling of incomplete records in actual records (RQ2)

| Database, stratum | n | Spec. flagged | Level 1: flagged / not / indeterminate | Depends on handling |
|---|---|---|---|---|
| VitalDB, arterial | 3,454 | 1,146 | 1,146 / 1,811 / 497 | 497 (14.4%) |
| VitalDB, other | 2,522 | 684 | 684 / 1,496 / 338 | 338 (13.4%) |
| MOVER, arterial | 9,095 | 4,404 | 4,404 / 3,881 / 810 | 810 (8.9%) |

| Database, stratum | n | Spec. flagged | Level 1: flagged / not / indeterminate | Depends on handling |
| --- | --- | --- | --- | --- |
| MOVER, other | 40,861 | 8,220 | 8,220 / 27,402 / 5,239 | 5,239 (12.8%) |

MOVER rows: whole case pool of the earlier study (49,956 anesthetics; Supplementary S2.2). VitalDB rows: all 5,976 cases; 4 cases of the “other” stratum had no pressure reading and were not classified, so the three classes of that row sum to 2,518.

TEMP-03 on actual VitalDB records (5,976 cases; window = last 30 minutes of anesthesia, the only part available in VitalDB): 3,138 (52.5%) adverse by the specification, of which 933 (15.6% of all cases) only because the window contained no reading; level 1: 2,838 pass, 37 adverse, 3,101 indeterminate; 170 cases had no temperature track.

#### S5.4 Other measures (RQ9; S1 masking of actual records)

- TEMP-03 (2,875 cases; $r_T$ = 0.2222 °C/min, the 99th percentile of MOVER minute-to-minute change): specification error 0.0497, 0.2205 and 0.5214 at k = 5, 15 and 30 minutes, with 0.0372, 0.1798 and 0.4915 of cases called adverse only because the masked window had no reading; level 1 error 0; level 2 error 0 with indeterminate 0.0403, 0.2024 and 0.4883.
- SUS-01: no fresh gas flow setting track was available in VitalDB; for $O_2$ + air + $N_2O$ flows (2,211 cases) the specification excluded all cases, so the measure could not be evaluated.
- PUL-01/02 (5,796 cases): specification exclusion 0.7050 (k = 5) and 0.9983 (k = 15); with at most one change per gap, error ≤ 0.0007 and indeterminate 0.0085–0.0980.
- BP-01 (MAP < 55 mmHg for > 20 minutes; 1,227 test cases): binary 0.0016 / 0; level 1 0.0008 / 0.1239; level 2 (r = 0.5) 0.0016 / 0.0016.

#### S5.5 Institution-level intervals (RQ10)

Table S5.5a gives the intervals on the main-split test cases only, with the reference flagged proportion of the same cases (post hoc, step 6, E4). The level-2 rate is the registered Learn-then-Test selection, which used calibration cases only, so no reselection was needed. Table S5.5b is the registered run, which used all cases including training and calibration cases (deviation 5 in S8); it is shown for comparison and is not used in the main text.

**Table S5.5a.** Test cases only (Stoye interval, $\beta = 0.05$).

| Database | Method | n | $p_L$ | $p_U$ | 95% interval | Reference flagged proportion (Wilson 95% CI) | Interval contains it |
| --- | --- | --- | --- | --- | --- | --- | --- |
| VitalDB | Level 1 | 1,055 | 0.3782 | 0.5441 | 0.3536–0.5693 | 0.4104 (0.3811–0.4404) | Yes |
| VitalDB | Level 2, LTT r = 3.0 | 1,055 | 0.2626 | 0.4825 | 0.2403–0.5078 | 0.4104 (0.3811–0.4404) | Yes |
| MOVER | Level 1 | 1,688 | 0.7316 | 0.8620 | 0.7139–0.8758 | 0.8075 (0.7880–0.8256) | Yes |
| MOVER | Level 2, LTT r = 3.1 | 1,688 | 0.5527 | 0.8323 | 0.5328–0.8473 | 0.8075 (0.7880–0.8256) | Yes |

The intervals were higher in MOVER at both levels and did not overlap with VitalDB’s. As fixed in advance, this is described as a difference in case mix, not a ranking of institutions.

**Definitions and coverage.** $p_L$ is the proportion of cases decided flagged and $p_U$ the proportion decided flagged or left indeterminate, so the reference flagged proportion lies in $[p_L, p_U]$ when no decided case is wrong. These are flagged proportions: $1 - p_U$ and $1 - p_L$ correspond to $P_{lo}$ and $P_{hi}$ of Propositions S7 and S7′, which are written for attainment (not flagged). Each 95% interval is Stoye’s interval for $[E[p_L], E[p_U]]$ ($\beta = 0.05$), for level 2 conditional on the selected rate. Neither table adds the allowance $\bar{\alpha}$ of Proposition S7′, and the 95% does not include the Learn-then-Test step; with both, Proposition S7′ guarantees coverage of at least $1 - \delta_{cal} - \beta = 0.85$ for level 2. Widened by 0.01 ($\bar{\alpha}$) at both ends, all four intervals in Table S5.5a still contain the reference proportion, and the VitalDB and MOVER intervals still do not overlap (nearest ends 0.5178 and 0.5228, level 2). Level 1 is not calibrated, so Proposition S7′ does not apply to it.

**Table S5.5b.** Registered run, all cases (comparison only).

| Database | Method | n | $p_L$ | $p_U$ | 95% interval |
| --- | --- | --- | --- | --- | --- |
| VitalDB | Level 1 | 2,640 | 0.3867 | 0.5383 | 0.3712–0.5542 |
| VitalDB | Level 2, LTT r = 3.0 | 2,640 | 0.2629 | 0.4886 | 0.2488–0.5046 |
| MOVER | Level 1 | 4,154 | 0.7292 | 0.8625 | 0.7178–0.8713 |
| MOVER | Level 2, LTT r = 3.1 | 4,154 | 0.5429 | 0.8303 | 0.5301–0.8399 |

#### S5.6 Measurement schedules (RQ11; VitalDB arterial reference, level 2, r = 2.6, no cuff error)

| Rule | $r_p$ | Readings/h | Readings/h (flagged) | Indeterminate | Error among decided |
| --- | --- | --- | --- | --- | --- |
| Margin | 2.5 | 18.3 | 24.2 | 0.0163 | 0.0181 |
| Margin | 3 | 18.9 | 25.1 | 0.0091 | 0.0218 |
| Margin | 4 | 20.7 | 27.5 | 0.0083 | 0.0180 |
| Margin | 6 | 24.4 | 31.9 | 0.0042 | 0.0118 |
| Slack | 2.5 | 15.2 | 16.9 | 0.0163 | 0.0181 |
| Slack | 6 | 19.2 | 19.5 | 0.0042 | 0.0118 |

All 2,640 cases (including calibration and training cases) were evaluated, as registered, and the rate was not recalibrated for these schedules. In sensitivity analysis 5 (test set), adding cuff error raised indeterminacy under these schedules to 42%–56% (Table S4.2 and run record).

#### S5.7 Statistical benchmark (RQ7) and gap attribution (Item 25)

- Black-box benchmark with Chow-type abstention, CRC on the main split: default 0.0938 indeterminate / 0.0104 error; regularized 0.0654 / 0.0171; learned ladder 0.1896 / 0.0085.

Cost of interpretability (ladder − black box): 0.0957 (95% CI 0.0760–0.1155) and 0.1242 (0.1033–0.1438).

- Gap attribution among the 192 test cases indeterminate at $r = 2.6$: the number of gaps that would need to be observed to decide the case was 1 in 86, 2 in 39, 3 in 23 and ≥4 in 44 (one-sided optimum; greedy: 55, 29, 28, 80). The median width between “possibly low” and “certainly low” minutes was 23.0 minutes.

### Supplementary Material S6. Post hoc analyses

All post hoc analyses were run after the registered results had been reported. For each step, the plan, including how each result would be read, was committed and tagged before the step’s code was written; code was tested on synthetic data and tagged before any real-data run; real-data runs were repeated and required to be byte-identical, and the adopted aggregate outputs were tagged. No step changed registered code or results. Readings fixed in advance were applied literally.

#### S6.1 Plans and tags

| Step | Plan version (tag, commit) | Code tag (commit) | Real-data output tag (commit) | Items |
| --- | --- | --- | --- | --- |
| 1 | 1 (posthoc-plan-r1, 40578ea) | posthoc-code-r1 (f693f38) | — (synthetic data only) | Code and synthetic tests for a–e |
| 2 | 1, addendum (posthoc-plan-r1a, b0401f0) | posthoc-code-r2 (02099f5) | posthoc-real-r1 | a: direction of H-B errors; b1–b4: excluded references; c: transparent comparators; d1: waveform reference; e: H-B tolerance definitions |
| 3 | 2 (posthoc-plan-r2, 49775b8); 2.1 (posthoc-plan-r2a, b13b431) | posthoc-code-r3a (57a38d5) | — (synthetic data only) | Code and synthetic tests for f and g |
| 4 | 2.2 (posthoc-plan-r2b, df50238) | posthoc-code-r4 (611505c) | posthoc-real-r2 (73a11cc) | f1–f5: decomposition of H-B; g: feature weights and ablation; h: severity of errors |

| Step | Plan version (tag, commit) | Code tag (commit) | Real-data output tag (commit) | Items |
|---|---|---|---|---|
| 5 | 2.3 (posthoc-plan-r2c, dd8914f) | posthoc-code-r5 (c53af31) | posthoc-real-r3 (f212f85) | D2–D7, D9: checks; D8: statistical triage under simulated cuff error |
| 6 | 2.4 (posthoc-plan-r2d, 70d8b44) | posthoc-code-r6 (4c66caa) | posthoc-real-r4 (bf77da1) | E1–E5: calibrated level 1, rate relaxation, excluded references, RQ10 on test cases, repeated-split percentiles |

#### S6.2 Steps 1–5

VitalDB, S2, main split (calibration 1,043, test 1,055 cases; paired test cases 863) unless stated. $\alpha = 1\%$.

##### S6.2.1 Real cuff records (H-B): direction of errors and decomposition (a, f1–f5, F1b, D2, D6)

**Table S6.2a.** Paired test cases (n = 863). f1, real cuff record; f2, the patient’s own reading times with arterial values.

| Record | Method | Flagged | Not flagged | Indeterminate | False flags | Missed flags | Error (95% Wilson CI) |
|---|---|---|---|---|---|---|---|
| f1, real cuff | Specification binary | 37 | 826 | 0 | 6 | 314 | 0.3708 (0.3392–0.4035) |
| f1, real cuff | Level 1 (carry 5) | 37 | 2 | 824 | 6 | 0 | 0.0070 (0.0032–0.0151) |
| f2, own times, arterial values | Specification binary | 29 | 834 | 0 | 0 | 316 | 0.3662 (0.3347–0.3988) |
| f2, own times, arterial values | Level 1 (carry 5) | 29 | 2 | 832 | 0 | 0 | 0.0000 (0.0000–0.0044) |

- f3: of the binary rule’s 314 missed flags on the real cuff record, 299 (95.2%) were also missed with arterial values at the cuff times (timing) and 15 (4.8%) were not (value). Among the missed flags, the median proportion of reference-low minutes falling in minutes not covered by any cuff reading was 0.94 (IQR 0.85–1.00). Reading fixed in advance: mainly due to coverage.

- F1b: the six false flags of the binary rule and of level 1 were the same cases; 77%–90% of their window minutes were uncovered.
- D2: level 2 with tolerance ($\delta = 26.0$ mmHg, $r = 0.5$) decided 14 paired test cases: 13 as not flagged (1 wrong) and 1 as flagged (correct). 27.9% of cuff readings in the windows were at least 91 mmHg ($65 + \delta$). Prediction recorded before running (almost all decided cases not flagged): held.
- D6: with cuff times shifted by −1, 0 and +1 minute, the binary rule’s error was 0.3708, 0.3708 and 0.3685, level 1’s 0.0070, 0.0070 and 0.0081, and that of level 2 with tolerance 0.0012 throughout.

**Table S6.2b.** Coverage of the cuff record under 5-minute carry-forward (f4, f4b): median (IQR) unless stated.

| Quantity | Paired test cases (n = 863), registered window | Paired, registered window within recorded time | Cuff-only cases (n = 2,331), registered window | Cuff-only, registered window within recorded time |
| --- | --- | --- | --- | --- |
| Uncovered minutes in the window | 184 (124.5–261.5) | 183 (123–259) | 17 (10–27) | 4 (1–7) |
| Proportion of the window uncovered, per case | 0.909 (0.876–0.945) | 0.908 (0.875–0.945) | 0.126 (0.074–0.210) | 0.032 (0.011–0.067) |
| Proportion of all window minutes uncovered | 0.9076 | 0.9071 | 0.1456 | 0.0522 |
| Longest interval between readings, minutes | 60 (60–61) | 60 (60–61) | 4 (3–5) | 4 (3–5) |
| Cases with an interval ≥ 15 minutes | 609 (70.6%) | 609 (70.6%) | 72 (3.1%) | 72 (3.1%) |
| Cases with an interval ≥ 30 minutes | 592 (68.6%) | 592 (68.6%) | 18 (0.8%) | 18 (0.8%) |
| Cases with fewer than two readings in the window (no interval) | 190 | 190 | 0 | 0 |

| Quantity | Paired test cases (n = 863), registered window | Paired, registered window within recorded time | Cuff-only cases (n = 2,331), registered window | Cuff-only, registered window within recorded time |
| --- | --- | --- | --- | --- |
| Cases without a reading in the window | 132 | 132 | 0 | 0 |

The longest interval uses readings in the window only and is summarized over cases with at least two readings (673 paired cases; all cuff-only cases); cases with fewer than two readings count as having no interval of 15 or 30 minutes. Recorded time: from minute 0 to the end of the VitalDB case recording. Registered windows of cuff-only cases started before recording in 2,195 cases, which is why the main text uses the within-recorded-time column. With the cuff-only window definition applied to paired cases (f4b), 86.9% of window minutes were uncovered.

- f5 (399 paired test cases with at least 10 minutes of anesthesia before the window start): cuff readings per hour, median (IQR), 26.25 (17.1–36.0) before the start of arterial monitoring and 1.14 (0.72–2.00) within the window; within-case difference −24.2 (−34.2 to −15.2); 145 (36.3%) had no cuff reading in the first 30 minutes of the window.

##### S6.2.2 Tolerance definitions for H-B (e) and cuff-minus-arterial variance (e5)

**Table S6.2c.** Level 2 with alternative reading tolerances, paired test cases (r selected by CRC on the calibration fold, as registered).

| Tolerance | $\delta$ or interval | Indeterminate (test) | Error (test) | r selected | Indeterminate, mean over repeated splits |
| --- | --- | --- | --- | --- | --- |
| Registered (same minute) | 26.0 mmHg | 0.9838 | 0.0012 | 0.5 | 0.9824 |
| e1, best time offset ($\tau = 0$ s) | 31.0 mmHg | 0.9907 | 0.0000 | 0.5 | 0.9913 |
| e2, optimistic window | 20.0 mmHg | 0.9594 | 0.0035 | 0.5 | 0.9629 |
| e3, level-dependent (4 bands) | — | 0.9896 | 0.0000 | 0.5 | 0.9907 |

| Tolerance | δ or interval | Indeterminate (test) | Error (test) | r selected | Indeterminate, mean over repeated splits |
| --- | --- | --- | --- | --- | --- |
| e4, conformalized quantile regression (Romano et al. 2019) 1 | median width 44.6 mmHg | 0.9930 | 0.0000 | 0.5 | 0.9960 |
| e4, conformalized quantile regression 4 | median width 43.5 mmHg | 0.9873 | 0.0012 | 0.5 | 0.9888 |

Reading of the result: under every alternative tolerance, at least 95.9% of paired cases remained indeterminate. Level 1, which uses no tolerance, already left 95.5% indeterminate in these cases, so the high indeterminacy reflects missing coverage first and the width of the tolerance second.

- e5: variance decomposition of cuff minus arterial MAP (same-minute pairs, training fold; 364 patients, 2,274 pairs): between-patient SD 7.48 mmHg, within-patient SD 11.49 mmHg; intraclass correlation (the between-patient share of the variance, one-way random-effects form (Shrout & Fleiss 1979)) 0.30 (patient-level bootstrap 95% CI 0.21–0.38).

##### S6.2.3 Cases excluded for an indeterminate reference (b1–b4)

- b1: the 813 cases had a median of 14 missing reference minutes (IQR 10–19); the median distance to a flagged label was 8 minutes and to a not-flagged label 6 minutes.
- b2: on the all-case main split of sensitivity analysis 16 (1,055 determinate and 325 indeterminate-reference test cases), level 2 ($r = 2.6$) made 16 errors among determinate cases and decided 191 indeterminate-reference cases. If a proportion $p$ of those decisions were wrong, total error = $(16 + 191p)/1,380$: 0.0116 at $p = 0$ and 0.1500 at $p = 1$; 2% is reached at $p = 0.061$, and 1% is not reached for any $p$.
- b3: against the interpolated reference of sensitivity analysis 7, 4 of the 191 decisions were wrong (total error $20/1,380 = 0.0145$).

- b4: tightening the reference with a physiological rate of 70 mmHg/min (99.9th percentile of adjacent-minute changes in training-fold arterial minutes) made only 4 of the 191 references determinate (none wrong).

##### S6.2.4 Waveform reference (d1, D4)

**Table S6.2d.** Numeric against waveform reference labels, 200 test cases (sensitivity analysis 15).

| Numeric label | Waveform flagged | Waveform not flagged |
| --- | --- | --- |
| Flagged | 74 | 8 |
| Not flagged | 16 | 102 |

Level 2 ($r = 2.6$) decided 159 cases (indeterminate 0.2050): 13 errors against the waveform reference (0.0650) and 2 against the numeric reference (0.0100). Of the 13, 2 were also errors against the numeric reference and 11 arose where the two references disagreed. In the frozen code, the waveform minute MAP is the arithmetic mean of valid samples (20–200 mmHg; at least half of the samples valid), not a beat-based mean (D4); in the 13 error cases, 8 to 46 window minutes lay on opposite sides of 65 mmHg under the two references, with median absolute differences of 2.5–8.5 mmHg.

Reading of the result: of 13 errors against the waveform reference, 2 were also errors against the numeric reference and 11 arose where the two references disagreed. The guarantee is therefore relative to the reference used for calibration: disagreement between plausible references translates directly into errors that calibration cannot control.

##### S6.2.5 Transparent comparators and the level-2 bound features (c, g, D3)

**Table S6.2e.** Comparators with Chow-type abstention, CRC on the main split, test set; learned ladder: indeterminate 0.1896, error 0.0085.

| Model | Indeterminate | Error | Learned ladder − model, indeterminate (95% CI) | Indeterminate at 1.0% error on the test-set trade-off curve |
| --- | --- | --- | --- | --- |
| Black box (default) | 0.0938 | 0.0104 | 0.0957 (0.0760–0.1155) | 0.0990 |
| Black box (regularized) | 0.0654 | 0.0171 | 0.1242 (0.1033–0.1438) | 0.0813 |
| L1-penalized logistic regression | 0.0853 | 0.0085 | 0.1043 (0.0816–0.1276) | 0.0757 |
| Explainable Boosting Machine, no interactions | 0.0872 | 0.0076 | 0.1024 (0.0820–0.1226) | 0.0769 |
| Learned ladder | 0.1896 | 0.0085 | — | 0.1761 |
| Level 3, Ornstein–Uhlenbeck bridge | 0.1498 | 0.0161 | — | 0.1892 |

- g: the L1 model ($C = 1$) kept 11 of 22 inputs, 4 of them bound features; the two largest standardized coefficients were the level-2 lower bounds at $r = 1$ (7.12) and $r = \infty$ (4.40). The EBM drew 71.6% of its total importance from the 12 bound features; its three most important terms were level-2 bounds at $r = 1$ and 2. Reading fixed in advance: relying mainly on the bounds.
- g (iii), ablation without the bound features: L1 indeterminate 0.0730 (error 0.0133), difference −0.0123 (95% CI −0.0247 to 0.0000); EBM 0.0995 (error 0.0085), difference 0.0123 (−0.0029 to 0.0293). Reading fixed in advance: no added value of the bound features is claimed for either model.
- D3: all inputs of the three statistical models were recomputed from the masked records alone and matched the frozen feature matrices bit for bit; no input used the reference, donor or masking parameters, identifiers or companion signals. The 22 inputs are 10

record summaries and the level-2 lower and upper bounds at $r = 1, 2, 3, 4, 6$ and $\infty$. EBM shape functions (g (iv)) are in the repository.

##### S6.2.6 Severity of errors (h; source of Table 2)

**Table S6.2f.** Reference-flagged test cases (n = 433) by the reference count of low minutes: decided flagged / indeterminate / not flagged.

| Method | >15–20 minutes (n = 98) | >20–30 minutes (n = 111) | >30 minutes (n = 224) |
| --- | --- | --- | --- |
| Specification binary | 67 / 0 / 31 | 105 / 0 / 6 | 220 / 0 / 4 |
| Level 1 (carry 5) | 67 / 26 / 5 | 105 / 5 / 1 | 220 / 4 / 0 |
| Level 2, global (r = 2.6) | 21 / 63 / 14 | 68 / 43 / 0 | 213 / 11 / 0 |
| Level 2, learned | 19 / 70 / 9 | 79 / 32 / 0 | 212 / 12 / 0 |
| Level 2, learned + companion | 20 / 69 / 9 | 75 / 36 / 0 | 214 / 10 / 0 |
| Level 3, OU bridge | 49 / 46 / 3 | 102 / 9 / 0 | 224 / 0 / 0 |

Reference low minutes among errors, median (IQR): binary-rule misses (41) 18 (17–20), 10 with more than 20 and 4 with more than 30; level-1 misses (6) 17.5 (16.25–18.75); level-2 misses (14) 17 (16.25–18), all in the >15–20 stratum; OU-bridge false flags (14) 10.5 (7.5–13). Descriptive only.

##### S6.2.7 Low reference values (D9)

Of 232,452 valid reference minutes in the 1,055 test cases, 117 were below 30 mmHg (68 cases) and 439 below 40 mmHg (124 cases). Both level-2 false flags began with a 22 mmHg reference minute at the window start, followed by a 23–24-minute gap and a 47–49 mmHg rise; such values pass the registered range but suggest flushing or zeroing, and treated as missing, both cases became indeterminate. One false flag each of the binary rule and level 1 contained a reading below 30 mmHg; none of the OU bridge’s 14 did.

##### S6.2.8 Statistical triage under simulated cuff error (D8)

Errors were added to S2 readings; CRC at $\alpha = 1\%$ on the error-added calibration fold; test set. Primary model: Normal(−1.92, 13.69) mmHg, from 2,274 same-minute pairs of the paired training fold (seed 30503; registered sensitivity analysis 5). Two-level model: bias −1.9, between-patient SD 7.5, within-patient SD 11.5 (seed 30501). Third model: band-specific mean and SD by arterial MAP (seed 30502). Model 3b: band mean plus a case intercept (SD 7.5) plus within-case error, seed 30503; because it shares the primary model’s seed, the two are not independent replicates.

**Table S6.2g.** Indeterminate proportion / error (all cases) on the test set.

| Method | No error | Primary | Two-level | Third | 3b |
|---|---|---|---|---|---|
| Level 2 with tolerance ($r = 0.5$) | 0.9735 / 0.0000 | 0.9678 / 0.0000 | 0.9441 / 0.0019 | 0.9782 / 0.0000 | 0.9659 / 0.0009 |
| Level 2, no tolerance | 0.1820 / 0.0152 ($r = 2.6$) | 0.7147 / 0.0398 ($r = \infty$) | 0.6976 / 0.0692 ($r = \infty$) | 0.7953 / 0.0180 ($r = \infty$) | 0.7915 / 0.0597 ($r = \infty$) |
| Black box (default) | 0.0938 / 0.0104 | 0.4123 / 0.0246 | 0.8028 / 0.0190 | 0.6322 / 0.0066 | 0.8626 / 0.0133 |
| Black box (regularized) | 0.0654 / 0.0171 | 0.4834 / 0.0171 | 0.8796 / 0.0123 | 0.5858 / 0.0123 | 0.8152 / 0.0133 |
| EBM, no interactions | 0.0872 / 0.0076 | 0.5043 / 0.0123 | 0.8483 / 0.0028 | 0.5744 / 0.0066 | 0.8825 / 0.0057 |
| L1 logistic | 0.0853 / 0.0085 | 0.5536 / 0.0142 | 0.8019 / 0.0076 | 0.5365 / 0.0114 | 0.8768 / 0.0057 |

Readings fixed in advance (primary model): the EBM decides more cases than level 2 with tolerance (difference −0.4635; 95% CI −0.4943 to −0.4331); because its test error (0.0123) exceeded $\alpha$ and its indeterminate proportion (0.5043) exceeded 50%, the text does not describe statistical triage as usable under cuff error. With patient-level offsets (two-level and 3b models), the statistical models left 80%–88% indeterminate.

##### S6.2.9 MOVER (D5, D7)

- D5: in the MOVER repetition ($r = 2.7$; 1,688 test cases), 245 cases were decided by level 1 but indeterminate at level 2. Gaps with at least one minute possibly below 65 mmHg at level 2 (3,638) had a median length of 4 minutes (IQR 3–4; 90th percentile 12).
- D7: of 4,154 MOVER arterial-line cases, all had cuff readings; cuff readings per hour during arterial monitoring, median 2.75 (IQR 1.76–4.49); 1,313 cases had at least three cuff readings during arterial monitoring with a median interval of at most 10 minutes. This met the threshold fixed in advance (at least 200 cases) for planning a MOVER repetition of H-B, which was not run.

#### S6.3 Step 6 (plan version 2.4)

The plan, including how each result would be read and one prediction, was committed and tagged before any step-6 code was written (posthoc-plan-r2d). Synthetic tests (17 of 17) passed in two byte-identical runs (posthoc-code-r6). The real-data analyses ran twice with byte-identical outputs, and every regression check against the registered values passed (posthoc-real-r4). The registered splits, the registered patient-level bootstrap (2,000 resamples, seed 20261202) and the registered repeated splits were used. Readings fixed in advance were applied literally.

**Table S6.3a.** Calibrated level 1 (E1). The carry-forward limit k was chosen by the registered conformal risk control rule ($\alpha = 1\%$) along the path $k = 30, 29, \ldots, 0$ minutes; in the frozen code, $k \leq 1$ means no carry-forward. Main split; bootstrap intervals with k and r held fixed.

| Database | Test cases | Selected k | Calibrated level 1: error / indeterminate / false flags / missed flags | Level 2, global: error / indeterminate / false flags / missed flags | Difference in indeterminate, level 2 − calibrated level 1 (95% CI) | Relative reduction as in H-A (i) (95% CI) | Reading fixed in advance |
| --- | --- | --- | --- | --- | --- | --- | --- |
| VitalDB | 1,055 | 5 | 0.0123 / 0.1659 / 7 / 6 | r = 2.6: 0.0152 / 0.1820 / 2 / 14 | 0.0161 (−0.0085 to 0.0424) | −0.0971 (−0.2752 to 0.0471) | No difference is claimed; calibrated level 1 exceeds α on the test set |
| MOVER | 1,688 | 9 | <0.0065 / 0.0664 / <11 / <11 | r = 2.7: <0.0065 / 0.2281 / 0 / <11 | 0.1617 (0.1428 to 0.1810) | −2.4375 (−3.1532 to −1.9538) | Level 2 is described as deciding fewer cases than calibrated level 1 |

Prediction recorded in the plan (VitalDB): the selected k would be at most 5, and level 2 would not be described as deciding more cases than calibrated level 1. Both held as worded ($k = 5$; no difference claimed). In VitalDB the calibrated limit equals the specification’s 5 minutes, so calibrated level 1 on the main split is the registered level 1.

**Table S6.3b.** Calibrated level 1 and level 2 over the 200 registered repeated splits, with k and r reselected in each split: mean (2.5th–97.5th percentile).

| Database | Quantity | Mean (2.5th–97.5th percentile) |
| --- | --- | --- |
| VitalDB | Calibrated level 1, indeterminate | 0.3079 (0.1288–0.3816) |
| VitalDB | Calibrated level 1, error | 0.0071 (0.0028–0.0156) |
| VitalDB | Level 2, indeterminate | 0.2040 (0.1575–0.2492) |
| VitalDB | Level 2, error | 0.0086 (0.0029–0.0190) |
| VitalDB | Difference in indeterminate, level 2 − calibrated level 1 | −0.1039 (−0.2060 to 0.0978) |
| VitalDB | Selected k (number of splits) | 3: 1; 4: 148; 5: 46; 6: 4; 7: 1 |
| MOVER | Calibrated level 1, indeterminate | 0.0629 (0.0493–0.0745) |

| Database | Quantity | Mean (2.5th–97.5th percentile) |
| --- | --- | --- |
| MOVER | Calibrated level 1, error | 0.0089 (<0.0065–0.0176) |
| MOVER | Level 2, indeterminate | 0.2244 (0.2005–0.2431) |
| MOVER | Level 2, error | 0.0092 (<0.0065–0.0165) |
| MOVER | Difference in indeterminate, level 2 − calibrated level 1 | 0.1615 (0.1356–0.1853) |
| MOVER | Selected k (number of splits) | 7: 2; 8: 14; 9: 90; 10: 52; 11: 30; 12: 11; 13: 1 |

The conformal rule selected a point in every split of both databases.

**Table S6.3c.** Relaxation of the rate (E2): main-split test set, level 2 global at the calibrated rate. Descriptive; no reading was fixed in advance.

| Quantity | VitalDB | MOVER |
| --- | --- | --- |
| Rate r (mmHg/min) | 2.6 | 2.7 |
| Test cases | 1,055 | 1,688 |
| Gaps with a reading on both sides | 58,953 | 119,378 |
| Relaxed gaps | 14,266 (24.2%) | 29,519 (24.7%) |
| Cases with at least one relaxed gap | 1,049 (99.4%) | 1,668 (98.8%) |
| Minutes in relaxed gaps, of all minutes without a reading | 34,908 of 180,764 (19.3%) | 75,508 of 411,278 (18.4%) |
| Decided cases with a relaxed gap | 859 of 863 | >99% of 1,303 |
| Errors in cases with a relaxed gap | 15 of 16 | <11 of <11 |
| Counterfactual (relaxed gaps treated as wholly unknown): decided cases that become indeterminate | 534 | 402 |
| Counterfactual: errors that become indeterminate | 14 | <11 |
| Counterfactual indeterminate proportion (derived from the counts above) | 0.6882 (726/1,055) | 0.4662 (787/1,688) |

Under the counterfactual, no decided case changed to the opposite label, and cases without a relaxed gap kept their registered decision. Within relaxed gaps, the computed lower and upper envelopes differed by at most $2.8 \times 10^{-14}$ mmHg (floating-point rounding) and never lay on opposite sides of 65 mmHg.

**Table S6.3d.** Cases excluded for an indeterminate reference (n = 813) and included cases (n = 2,640), VitalDB (E3). SMD = indeterminate minus determinate group; continuous variables use means and the pooled SD $\sqrt{((s_1^2 + s_0^2)/2)}$, categories use proportions; $|SMD| \geq 0.1$ was fixed in advance as imbalance. Sex, body mass index and emergency operation are from the VitalDB clinical table (no case lacked a row). Surgery categories with fewer than 20 cases in either group are merged as “other”, distinct from VitalDB’s own category “Others”.

| Variable | Indeterminate reference, median (IQR) or n (%) | Determinate reference, median (IQR) or n (%) | SMD | Imbalance |
| --- | --- | --- | --- | --- |
| Age, years | 61.0 (52.0–70.0) | 61.0 (51.0–69.0) | 0.016 | |
| Female | 382 (47.0%) | 1,132 (42.9%) | 0.083 | |
| Male | 431 (53.0%) | 1,508 (57.1%) | −0.083 | |
| Body mass index, $kg/m^2$ | 22.8 (20.7–25.1) | 23.0 (20.7–25.1) | −0.004 | |
| ASA 1 | 180 (22.1%) | 535 (20.3%) | 0.046 | |
| ASA 2 | 495 (60.9%) | 1,612 (61.1%) | −0.004 | |
| ASA 3 | 111 (13.7%) | 405 (15.3%) | −0.048 | |
| ASA 4 | 7 (0.9%) | 26 (1.0%) | −0.013 | |
| ASA missing | 20 (2.5%) | 62 (2.3%) | 0.007 | |
| Emergency, no | 714 (87.8%) | 2,279 (86.3%) | 0.045 | |
| Emergency, yes | 99 (12.2%) | 361 (13.7%) | −0.045 | |
| Biliary/pancreas | 85 (10.5%) | 239 (9.1%) | 0.047 | |
| Colorectal | 90 (11.1%) | 253 (9.6%) | 0.049 | |
| Hepatic | 40 (4.9%) | 212 (8.0%) | −0.127 | Yes |
| Major resection | 143 (17.6%) | 429 (16.2%) | 0.036 | |
| Minor resection | 159 (19.6%) | 349 (13.2%) | 0.172 | Yes |
| Others (VitalDB category) | 121 (14.9%) | 421 (15.9%) | −0.029 | |
| Stomach | 102 (12.5%) | 338 (12.8%) | −0.008 | |
| Transplantation | 38 (4.7%) | 252 (9.5%) | −0.190 | Yes |
| Other (merged, <20 in a group) | 35 (4.3%) | 147 (5.6%) | −0.058 | |
| Surgery duration, minutes | 140.0 (95.0–215.0) | 160.0 (101.8–235.0) | −0.172 | Yes |
| Window length, minutes | 194.0 (141.0–268.0) | 205.0 (143.0–284.0) | −0.108 | Yes |
| Valid reference minutes | 176.0 (126.0–250.0) | 198.0 (136.0–277.2) | −0.195 | Yes |

| Variable | Indeterminate reference, median (IQR) or n (%) | Determinate reference, median (IQR) or n (%) | SMD | Imbalance |
| --- | --- | --- | --- | --- |
| Proportion of window minutes missing | 0.0751 (0.0457–0.1206) | 0.0299 (0.0116–0.0556) | 0.755 | Yes |
| Longest run of missing minutes | 13.0 (9.0–17.0) | 5.0 (2.0–10.0) | 0.265 | Yes |
| Certainly low minutes | 8.0 (3.0–12.0) | 7.0 (1.0–26.0) | −0.498 | Yes |
| Certainly low plus missing minutes | 21.0 (18.0–25.0) | 13.0 (8.0–36.0) | −0.135 | Yes |

The last five rows differ by construction, because an indeterminate reference is defined by its missing minutes. RQ10 on test cases (E4) is in Table S5.5a, and the repeated-split percentiles (E5) are in Table S3.4.

#### S6.4 Evidence status of each conclusion

**Table S6.4.** Evidence status of each conclusion in the article.

| Conclusion in the article | Evidence | Status |
| --- | --- | --- |
| Level 2 did not reduce indeterminacy relative to level 1 (VitalDB) | H-A (i), (ii) | Registered primary |
| Same in MOVER, with more indeterminacy at level 2 | H-A repetition | Registered (repetition) |
| Mean level-2 error over 200 splits ≤ 1% | H-A (iii) | Registered primary |
| Percentiles over the 200 splits | E5 (Item 19) | Registered quantity, computed post hoc (deviation) |
| At level 1’s error (1.2%), level 2 left more cases indeterminate (VitalDB main split) | Level-2 trade-off curve; level-1 point | Registered quantity (trade-off curve); comparison descriptive |
| Calibrated carry-forward: 5 minutes in VitalDB (no difference on the main split; level 2 decided more on average over splits); 9 minutes in MOVER (decided more than level 2) | E1 | Post hoc (plan v2.4) |
| Level 2 relaxed its rate in 24%–25% of gaps; treating those gaps as unknown, 68.8% (VitalDB) and 46.6% (MOVER) indeterminate | E2 | Post hoc (plan v2.4) |
| Learned rates and companion signals did not help | H-C, H-C′ | Registered secondary |
| Donor variability as large as the method difference | Sensitivity analyses 14, 18 | Registered sensitivity |
| Three-valued errors near the threshold; binary misses long hypotension | Severity analysis (h); Table 2 | Post hoc (plan v2.2) |

| Conclusion in the article | Evidence | Status |
| --- | --- | --- |
| Statistical classifiers decided more cases with exact readings; the additive model drew 71.6% of its importance from level-2 bounds, but removing them changed abstention little | RQ7; (c), (g) | Registered descriptive (RQ7); post hoc (plan v1, v2, v2.2) |
| Real cuff records: 98.4% indeterminate; binary error 37.1% | H-B | Registered descriptive |
| Indeterminacy with real cuff records is due to coverage; cuffs cycled 1.1/h after cannulation | (f3)–(f5) | Post hoc (plan v2–2.2) |
| With cuff error, even no assumption errs (4.0%) | Sensitivity analysis 5 | Registered sensitivity |
| With patient-level cuff offsets, statistical models leave 80%–88% indeterminate | D8 | Post hoc simulation (plan v2.3) |
| Cuff-only patients (level 2 with the 26.0 mmHg tolerance): 97.3%–99.4% indeterminate after transport | H-D0, $\Gamma$ analysis | Registered secondary |
| H-D not supported | H-D | Registered secondary |
| Reference exclusion: worst case 15.0%; recalibrated 73.0% indeterminate | Sensitivity analysis 16 | Registered sensitivity |
| Reference exclusion: best case 1.2%; interpolated 1.4% | (b2), (b3) | Post hoc (plan v1) |
| Excluded cases clinically similar; shorter operations, different surgery mix | E3 | Post hoc (plan v2.4) |
| Waveform reference: 6.5% error; 11 of 13 from reference disagreement | Sensitivity analysis 15; (d) | Registered sensitivity; post hoc |
| Both level-2 false flags from first-minute 22 mmHg | D9 | Post hoc (plan v2.3) |
| Margin-based schedules decide nearly all cases (arterial values) | RQ11 | Registered exploratory |
| Aliasing only in the 5-minute stratum | H1, H2 | Registered secondary |
| Specifications differ in handling incomplete records, in opposite directions for blood pressure and temperature | RQ1 (two AI-assisted readings; human reader not done) | Registered descriptive, with deviation |

### Supplementary Material S7. Specification audit (RQ1)

**Sources.** A: MPOG SDF Measure Appendix, Version 2020 (updated 10/5/2021; file `SDF_MeasureAppendix2020.pdf`, 147 pages, SHA-256 6F1C6243…336C1B61), the version used in this study. B: Measure Appendix, Version 2021 (updated 12/21/2022; `MeasureAppendix2021.pdf`, 105 pages, SHA-256 8F169EB2…ED56CA24), consulted only for differences in wording. Page numbers are the printed footer numbers (in A, physical page =

footer + 2; in B they coincide). The online specification (spec.mpog.org) requires a login and was not consulted.

**Readings.** The first reading was by an AI model (27 November 2026). The second was a blinded verbatim extraction by a second AI tool on the same day, which declared that it had not seen the first; it gave 131 quotations with page numbers, each under 15 words and checked by program against the text of the cited page. Its labels were its own and were translated for Table S7.2; the registered categories were refined after the two readings were compared (Methods).

**Categories (registered).** R0, the record’s time structure is itself the object; D, success is defined by documentation; R1, missing data presumed normal; R2, missing data presumed adverse; R3, exclusion; R4, separate reporting; R5, explicit defaults.

**Table S7.1.** Reconciled classification.

| Measure (pages) | What the text says about incomplete records | Reconciled category | Did the two readings differ? |
| --- | --- | --- | --- |
| BP-01 (5–8), BP-03 (13–16) | The window starts at the first reading; each reading is credited for at most 5 minutes; how time beyond that, or a case without readings, is counted is not stated | R1, implied by the 5-minute credit, not stated | Yes: missing presumed normal vs not stated |
| BP-02 (9–12) | Only intervals between consecutive readings are defined; the first and last segments and a single reading are not addressed; no artifact rule | R0 | No |
| NMB-01 (60–62), NMB-02 (63–66), TEMP-01 (111–116), TEMP-02 (117–120), TRAN-01 (126–130) | Success is a documented action; NMB-02 also has a time path | D | Yes: missing presumed adverse vs the record itself is audited |
| ABX-01 (135–139) | Missing incision and procedure start times give “Flagged”, in the same label group as failures; whether Flagged counts as failure is not stated | D (scoring of Flagged not stated) | Partly: presumed adverse (inferred) vs other |

| Measure (pages) | What the text says about incomplete records | Reconciled category | Did the two readings differ? |
|---|---|---|---|
| PUL-01, PUL-02 (86–93) | Missing height or sex, or fewer than 45 valid tidal volumes: excluded; missing PIP: included; missing PEEP: set to 0 | R3 + R5 | No |
| PUL-03 (94–97) | Fewer than 45 minutes of tidal volume: excluded; missing median PEEP reported as “no PEEP data available”; in the PIP − PEEP filter the same missing value is set to 0 | R3 + R4 + R5 | Partly: the first reading did not list the exclusion* |
| SUS-01 (107–110) | Excluded if coverage is below 80% or manual entry above 20%; each value covers at most 1 minute; mean over recorded minutes only | R3 | No |
| TEMP-03 (121–125) | No reading of at least 36 °C in the window, including no reading at all, counts as the adverse outcome | R2 | No |
| TRAN-02 (131–134) | No repeat test within 18 hours after the end of anesthesia counts as success (stated) | R1, stated | No |

*Corrected when the quotations were assembled (8 December 2026): the comparison of 27 November had counted PUL-03 as agreement and the reconciled category as R4 + R5. The extraction listed the 45-minute requirement as an exclusion (Table S7.2), as for PUL-01 and PUL-02. Counts in the main text: agreement for 6 measures, difference for 7, partial difference for 2.

**Table S7.2.** Quotations on incomplete records, with the blinded extraction’s label.

Quotations are verbatim from A unless marked B; the footer page follows each. Square brackets are our summaries, not quotations. All 59 quotations in this section (51 distinct texts) were taken from the extraction and checked again by program on 8 December 2026 against the text layer of the cited page of the same files (all found; each under 15 words).

| Measure (pages) | Quotations (page) | Extraction’s label |
| --- | --- | --- |
| BP-01 (5–8) | “First Blood Pressure Reading after the latest of these 3 times” (6); “will attribute the responsible provider for a max of 5 minutes” (6); “this duration is also capped at 5 minutes” (6); “the higher MAP will be used to determine measure compliance” (6). [Nothing on time beyond 5 minutes, a case without readings or a missing baseline.] | Not stated |
| BP-02 (9–12) | “greater than ten minutes between consecutive blood pressure readings” (10); “Blood pressure monitoring with ≤10-minute gap in measurement interval.” (10); “The measure will capture non-invasive and invasive BP measurements.” (10). [Nothing on the first and last segments, on merging sources or on artifacts.] | The record itself is audited; a case without readings: not stated |
| BP-03 (13–16) | “First Blood Pressure Reading after the latest of these 3 times” (14); “MAP <65mmHG that does not exceed cumulative time of 15 minutes” (14); “will attribute the responsible provider for a max of 5 minutes” (14); “this duration is also capped at 5 minutes” (14); “the higher MAP will be used to determine measure compliance” (14). [The window ends at room exit, else data-capture end, else anesthesia end (14). Nothing on time beyond 5 minutes, a case without readings or a missing baseline.] | Not stated |
| NMB-01 (60–62) | “Patients that were not extubated in the immediate post-operative period.” (60; exclusion); “AFTER last dose or stopping of infusion of neuromuscular blocker and before earliest” (61); “Documentation of a Train of Four count (1, 2, 3, or 4), sustained tetany” (61) | The record itself is audited |
| NMB-02 (63–66) | “Documentation of neostigmine, Sugammadex, and/or edrophonium before earliest extubation.” (64); “A period of greater than 3 hours exists between last dose of non-depolarizing medication” (64); “An acceleromyography ratio of ≥ 0.9 documented after last dose of NMB” (64) | The record itself is audited; the time path needs no record of reversal |
| PUL-01 (86–89) | “Cases without a documented sex” (86); “Cases without a documented height” (86); “at least 45 valid values of actual tidal volume or set tidal volume” (87); “If no PIP documented, PIP is considered null and tidal volume is included.” (87); “Assume PEEP = 0.” (87) | Case excluded; other (missing PIP or PEEP) |

| Measure (pages) | Quotations (page) | Extraction’s label |
| --- | --- | --- |
| PUL-02 (90–93) | “Cases without a documented height” (90); “For a case to be included for the PUL-01 measure” (91; wording copied from PUL-01); “If no PIP documented, PIP is considered null and tidal volume is included.” (91); “Assume PEEP = 0.” (91) | As PUL-01 |
| PUL-03 (94–97) | “there must be at least 45 cumulative minutes of actual tidal volume” (95); “If no weight is recorded, the case is included.” (95); “Determine no PEEP data available.” (95; median PEEP); “Assume PEEP = 0.” (95; PIP − PEEP filter); “This measure is informational only.” (95) | Case excluded (tidal volume); other (missing weight included; no PEEP data a separate state, its scoring not stated) |
| SUS-01 (107–110) | “Cases with >20% of Fresh Gas Flow values manually entered during the case” (107); “There must be fresh gas flows documented for 80% of the total time” (108); “each value is valid for up to one minute” (108); “divided by the total number of minutes that have a documented gas flow” (108) | Case excluded; other (1-minute validity; mean over recorded minutes) |
| TEMP-01 (111–116) | “Cases with documentation of an active warming device applied” (112); “at least one temperature greater than or equal to 36.0°C within the 30 minutes” (112); “If temperature site not present in physiologic concept, refer to intraop notes.” (112) | The record itself is audited |
| TEMP-02 (117–120) | “at least one core temperature documented between Anesthesia Start and Patient out of Room” (117); “Peripheral Temperatures (not compliant):” (118); “If temperature site is not present in physiologic concept, will refer to intraop notes.” (118) | The record itself is audited |
| TEMP-03 (121–125) | “for whom no body temperature was greater than or equal to 36 degrees Celsius” (121); “30 minutes immediately before or the 15 minutes immediately after anesthesia end time” (122); “this measure will only capture data documented by the anesthesia provider” (122; sites that do not submit recovery-room data) | Missing counts as failure |
| TRAN-01 (126–130) | “have a hemoglobin or hematocrit value documented prior to transfusion” (126); “ASPIRE will default to 350ml/unit.” (126); “must be present within 90 minutes before each administration” (127); “if there are no intraoperative notes available, the measure will review physiologic data” (128; bypass times) | The record itself is audited; other (unit conversion; inferred bypass times) |

| Measure (pages) | Quotations (page) | Extraction’s label |
| --- | --- | --- |
| TRAN-02 (131–134) | “No hematocrit or hemoglobin checked within 18 hours of anesthesia end.” (132; listed under Success); “If the lowest of these values is ≤10g/dL or ≤30%, the case will pass.” (132) | Passes by default |
| ABX-01 (135–139) | “surgical incision time or procedure start time, the case will be flagged for review” (136); “Flagged - Incision/procedure start time documented: No” (137); “in the electronic medication administration record will be flagged for review” (137) | Other (whether Flagged counts as failure is not stated) |

**Notes to Table S7.2.**

- **Boundary at 15 minutes.** The description, “intraoperative hypotension (MAP < 65 mmHg) was sustained for less than 15” (13), makes exactly 15 minutes a failure; the success rule, “does not exceed cumulative time of 15 minutes” (14), and the attribution rule, “whose individual cumulative MAP < 65mmHG exceeds the 15-minute timeframe” (14), make it a success. The text thus supports both the “>15” and “≥15” readings compared in Supplement S5.2. BP-01 has the same wording at 20 minutes.

- **The 2021 appendix (B).** It lists each measure on two pages, with a description and a link to the online specification but no inclusion or success fields. Two descriptions are reversed in direction, with the same numbers and windows: TEMP-03, “for whom at least one body temperature greater than or equal to 36 degrees” (B 86), against “for whom no body temperature was greater than or equal to 36 degrees Celsius” (A 121); TRAN-02, “post transfusion hemoglobin or hematocrit value less than or equal to 10 g/dL” (B 100), against “hemoglobin or hematocrit value greater than or equal to 10 g/dL or 30%” (A 131).

- **Rules not classified.** Rules on secondary elements that the extraction labeled “other” (TRAN-01 unit conversion and bypass times; ABX-01 medication-record entries) were not given a separate category.
- **Measure window in this study.** The registered window ran from the first valid reading after anesthesia start to anesthesia end in both databases (Methods), whereas the specification’s window also uses room and data-capture times (BP-03 row).

### Supplementary Material S8. Deviations from the registration

| # | Deviation | When, relative to results | Effect |
| --- | --- | --- | --- |
| 1 | VitalDB waveform files read by a new reader following the VitalDB file format, because the frozen reader could not parse them; the frozen preparation code was otherwise run unchanged | Before any waveform result | Sensitivity analysis 15 only |
| 2 | MOVER: 22 repetition cases without anesthesia start and end times excluded under the registered Item 13 rule (7,997 → 7,975), after the frozen code stopped on them | After the stop, before any result of that step | MOVER repetition |
| 3 | Sensitivity analysis 17: 98 transplant cases excluded, against 105 listed in the registration; the registration counted the study population, the run the 2,640 reference-determinate arterial cases to which the exclusion applies (note to Table S4.1) | After results | Sensitivity analysis 17 only |
| 4 | 2.5th–97.5th percentiles over repeated splits (Item 19) not reported by the registered run; supplied post hoc | After results | Reporting only (step 6, E5; Table S3.4) |
| 5 | Institution-level intervals (RQ10) computed on all cases rather than test cases only | After results | RQ10; test-set version post hoc (step 6, E4; Table S5.5a); all four intervals contain the reference proportion |
| 6 | Specification audit (RQ1): registered blind human reading not done; two AI-assisted readings reported without an agreement statistic | After results | RQ1 |
| 7 | Of the 20 entries in the registered run’s deviation log, three correspond to items 1 and 2. None of the others affected an analysis: two record code changes made before any real data were read; twelve, procedural stops and restarts (including computer restarts and monitoring stops); one, the re-download of two truncated waveform files; one, a re-run of a step as a check, byte-identical to the original; and one, a change to the layout of a figure after it had been drawn, with no value changed | During the run | None |
| 8 | Learned ladders (H-C, H-C′; both not supported) kept in Table 2 and Figure 2 for comparison; Item 23 planned to move a failed learned ladder to the Supplement | After results | Presentation only |

| # | Deviation | When, relative to results | Effect |
|---|---|---|---|
| 9 | Item 23 asked, if H-A (ii) or (iii) failed, for the size of the failure and an examination of exchangeability. H-A (ii) failed (upper bound 2.27% against 2%). Exchangeability was not examined separately: calibration and test sets were random patient-level splits, and over 200 repeated splits the mean error was 0.86% (2.5th–97.5th percentiles 0.29%–1.90%) | After results | Interpretation of H-A (ii) only |
| 10 | Illustrative three-valued Clinical Quality Language rendering of BP-03 and TEMP-03 (Item 25) not provided | After results | None on any analysis |
| 11 | Ethics: the registration stated that a determination of exemption from ethics review would be requested; instead, the Biomedical Ethics Committee of Anhui Medical University reviewed and approved the study (No. 81260698) | Approval effective 9 December 2026 | None on any analysis |

### Supplementary Material S9. Reporting checklists

Locations refer to sections of the main text and of this Supplementary Material. RECORD items are listed with the STROBE item they extend.

**Table S9.1.** RECORD (Benchimol et al., 2015) with STROBE items.

| Item | Recommendation (abbreviated) | Location |
|---|---|---|
| STROBE 1 | Study design in title or abstract; informative abstract | Title; Abstract |
| RECORD 1.1 | Type of data and names of databases | Abstract, Materials and Methods (VitalDB, intraoperative recordings; MOVER, electronic health records) |
| RECORD 1.2 | Geographic region and time frame | Abstract; Methods, Data sources |
| RECORD 1.3 | Linkage between databases | Not applicable: no individual records were linked. MOVER supplied reading times only, assigned to VitalDB cases by a seeded draw (Methods, Recording conditions) |
| STROBE 2 | Scientific background and rationale | Background and Significance |
| STROBE 3 | Objectives and prespecified hypotheses | Objective; Methods, Hypotheses |
| STROBE 4 | Key elements of study design | Methods, Study design, registration and reporting |
| STROBE 5 | Setting, locations, periods | Methods, Data sources |
| STROBE 6 | Eligibility criteria and selection | Methods, Data sources; Measure and reference |
| RECORD 6.1 | Methods of population selection (codes, algorithms) | Methods, Data sources and Measure and reference; Supplementary S2.2, S2.4 |
| RECORD 6.2 | Validation studies of the codes or algorithms | Methods, Measure and reference (2020 MPOG artifact rules); waveform reference comparison (Results, Uncertainty in the reference; S6.2.4) |

| Item | Recommendation (abbreviated) | Location |
| --- | --- | --- |
| RECORD 6.3 | Flow diagram if linkage | Not applicable (no linkage); study flow in Table 1 |
| STROBE 7 | Outcomes, exposures, predictors | Methods, Measure and reference; Methods compared |
| RECORD 7.1 | Complete list of codes and algorithms | Methods; Supplementary S1 (theory), S2.4; code in the repository |
| STROBE 8 | Data sources and measurement | Methods, Data sources; Measure and reference; Recording conditions |
| STROBE 9 | Efforts to address bias | Methods, Error and calibration; Hypotheses; post hoc plans committed in advance (Methods, Post hoc analyses) |
| STROBE 10 | Study size | Results, Study population (expected and actual test-set size) |
| STROBE 11 | Quantitative variables | Methods, Measure and reference; Error and calibration |
| STROBE 12 | Statistical methods, subgroups, missing data, sensitivity analyses | Methods, Error and calibration; Hypotheses; Missing data and exclusions; Supplementary S4 |
| RECORD 12.1 | Extent of investigators’ access to the database population | Statements, Data availability; Methods, Software, reproducibility and data protection (full access to both de-identified databases; MOVER processed only on the first author’s computer) |
| RECORD 12.2 | Data cleaning methods | Methods, Measure and reference; Supplementary S2.2, S2.4 |
| RECORD 12.3 | Linkage methods and quality | Not applicable |
| STROBE 13 | Participants at each stage; flow diagram | Results, Study population; Table 1 |
| RECORD 13.1 | Selection, including filtering on data quality | Table 1; Methods, Missing data and exclusions; Supplementary S2.2 |
| STROBE 14 | Descriptive data; missing data per variable | Table 1; Supplementary Table S6.3d |
| STROBE 15 | Outcome events or summary measures | Results; Table 2 |
| STROBE 16 | Main results with precision | Results, Primary hypothesis; Tables 2 and 3 |
| STROBE 17 | Other analyses | Results, Other assumptions to Secondary and exploratory results; Supplementary S4–S6 |
| STROBE 18 | Key results | Discussion, Principal findings |
| STROBE 19 | Limitations | Discussion, Limitations |
| RECORD 19.1 | Implications of using data not created to answer the research question | Discussion, Limitations (reference indeterminacy, in-range artifacts, charted versus measured times, single center) |
| STROBE 20 | Interpretation | Discussion |
| STROBE 21 | Generalisability | Discussion, Who can use this approach; Limitations |
| STROBE 22 | Funding | Statements, Funding |
| RECORD 22.1 | Access to protocol, raw data and code | Methods, Study design (osf.io/tj6mu); Statements, Data availability |

**Table S9.2.** STARD 2015 (Bossuyt et al., 2015) items on indeterminate and missing results.

| Item | Recommendation (abbreviated) | Location |
| --- | --- | --- |
| STARD 15 | How indeterminate index test or reference standard results were handled | Methods, Measure and reference (three-valued reference; indeterminate references excluded); Error and calibration (indeterminate decisions not counted as errors, and the alternative count reported) |
| STARD 16 | How missing data on the index test and reference standard were handled | Methods, Measure and reference; Missing data and exclusions; Results, Uncertainty in the reference |
| STARD 23 | Cross tabulation of index test results, including indeterminate results, by the reference standard | Table 2; Supplementary Table S6.2f |

### References (Supplementary Material)


- Angelopoulos AN, Bates S, Fisch A, et al. Conformal risk control. In: *International Conference on Learning Representations (ICLR)*; 2024. arXiv:2208.02814.
- Benchimol EI, Smeeth L, Guttmann A, et al. The REporting of studies Conducted using Observational Routinely-collected health Data (RECORD) statement. *PLoS Med* 2015;12(10):e1001885. doi:10.1371/journal.pmed.1001885
- Bossuyt PM, Reitsma JB, Bruns DE, et al. STARD 2015: an updated list of essential items for reporting diagnostic accuracy studies. *BMJ* 2015;351:h5527. doi:10.1136/bmj.h5527
- Chow CK. On optimum recognition error and reject tradeoff. *IEEE Trans Inf Theory* 1970;16(1):41–6. doi:10.1109/TIT.1970.1054406
- Dill DL. Timing assumptions and verification of finite-state concurrent systems. In: Sifakis J, ed. *Automatic Verification Methods for Finite State Systems*. Lecture Notes in Computer Science, vol 407. Berlin: Springer; 1990:197–212. doi:10.1007/3-540-52148-8_17

- Goldstein H, Spiegelhalter DJ. League tables and their limitations: statistical issues in comparisons of institutional performance. *J R Stat Soc Ser A Stat Soc* 1996;159(3):385–409. doi:10.2307/2983325
- Imbens GW, Manski CF. Confidence intervals for partially identified parameters. *Econometrica* 2004;72(6):1845–57. doi:10.1111/j.1468-0262.2004.00555.x
- Lee HC, Jung CW. VitalDB, a high-fidelity multi-parameter vital signs database in surgical patients (version 1.0.0). PhysioNet; 2022. doi:10.13026/czw8-9p62
- Lee HC, Park Y, Yoon SB, et al. VitalDB, a high-fidelity multi-parameter vital signs database in surgical patients. *Sci Data* 2022;9(1):279. doi:10.1038/s41597-022-01411-5
- McShane EJ. Extension of range of functions. *Bull Am Math Soc* 1934;40(12):837–42. doi:10.1090/S0002-9904-1934-05978-0
- Micchelli CA, Rivlin TJ. A survey of optimal recovery. In: Micchelli CA, Rivlin TJ, eds. *Optimal Estimation in Approximation Theory*. New York: Plenum Press; 1977:1–54. doi:10.1007/978-1-4684-2388-4_1
- Romano Y, Patterson E, Candès EJ. Conformalized quantile regression. In: *Advances in Neural Information Processing Systems 32*; 2019:3543–53.
- Shrout PE, Fleiss JL. Intraclass correlations: uses in assessing rater reliability. *Psychol Bull* 1979;86(2):420–8. doi:10.1037/0033-2909.86.2.420
- Stoye J. More on confidence intervals for partially identified parameters. *Econometrica* 2009;77(4):1299–315. doi:10.3982/ECTA7347
- The YK, Timmer J. Analysis of single ion channel data incorporating time-interval omission and sampling. *J R Soc Interface* 2006;3(6):87–97. doi:10.1098/rsif.2005.0078

- Topkis DM. Minimizing a submodular function on a lattice. *Oper Res* 1978;26(2):305–21. doi:10.1287/opre.26.2.305
- Tsybakov AB. *Introduction to Nonparametric Estimation*. New York: Springer; 2009. doi:10.1007/b13794
- Whitney H. Analytic extensions of differentiable functions defined in closed sets. *Trans Am Math Soc* 1934;36(1):63–89. doi:10.1090/S0002-9947-1934-1501735-3
- Zhang X, Wang S, Yin L. Invasive arterial and non-invasive blood pressure-derived hypotension labels in VitalDB: a retrospective time-series analysis. *BMC Anesthesiol* 2026. Published online December 10, 2026. doi:10.1186/s12871-026-04469-5
